# Association of Mean HbA1c and HbA1c Variability With Mortality and Vascular Outcomes in Adults ≥75 Years With Type 2 Diabetes

**DOI:** 10.64898/2026.12.29.26371620

**Authors:** Paula Lorenzana-Honorato, María Victoria Castell-Alcalá, Alicia Gutiérrez-Misis, Isabel Uriarte-Ayestarán, Carmen de Burgos-Lunar, José Mostaza, Francisco Javier San Andrés-Rebollo, Juan Cárdenas-Valladolid, Miguel Ángel Salinero-Fort

## Abstract

**Background:** The prognostic relevance of long-term HbA1c variability in very old adults with type 2 diabetes mellitus (T2DM) remains incompletely understood, particularly in relation to mean HbA1c levels. We evaluated the joint associations of mean HbA1c and HbA1c variability with mortality and vascular outcomes in adults aged ≥75 years with T2DM.

**Methods:** Population-based retrospective cohort study including 75,607 adults aged ≥75 years with T2DM from the Aged-Madrid Study. Mean HbA1c was categorized as <6.5%, 6.5-8.0%, or >8.0%, and HbA1c variability as low-to-moderate or high according to the coefficient of variation, generating six glycaemic phenotypes. Outcomes included all-cause mortality, cardiovascular mortality, myocardial infarction, stroke, peripheral artery disease, and composite cardiovascular outcomes. Multivariable Cox and Fine-Gray models were used.

**Results:** During 5 years of follow-up, 24,942 deaths (6,568 cardiovascular), 2,606 strokes, 954 myocardial infarctions, and 1,300 peripheral artery disease events were recorded. Compared with the reference phenotype (HbA1c 6.5-8.0% with low-to-moderate variability), higher all-cause mortality was observed across phenotypes, with hazard ratios (HRs) of 1.324 (95% CI 1.244-1.409) for HbA1c >8.0% with low-to-moderate variability, 1.375 (95% CI 1.326-1.425) for HbA1c 6.5-8.0% with high variability, 1.542 (95% CI 1.443-1.648) for HbA1c <6.5% with high variability, and 1.604 (95% CI 1.530-1.680) for HbA1c >8.0% with high variability.

For cardiovascular mortality, adjusted Fine-Gray subdistribution hazard ratios were 1.149 (95% CI 1.018-1.297) for HbA1c >8.0% with low-to-moderate variability, 1.223 (95% CI 1.140-1.313) for HbA1c 6.5-8.0% with high variability, 1.369 (95% CI 1.203-1.557) for HbA1c <6.5% with high variability, and 1.392 (95% CI 1.272-1.523) for HbA1c >8.0% with high variability. The 5-year cumulative incidence of cardiovascular death ranged from 7.57% in the reference group to 12.28-12.44% in the high-variability phenotypes.

In contrast, the primary composite outcome (non-fatal vascular events) was chiefly associated with HbA1c levels >8.0%, regardless of variability status, with similar HRs in the low-to-moderate and high-variability groups (1.298 and 1.284, respectively).

**Conclusions:** In adults aged ≥75 years with T2DM, HbA1c variability was strongly associated with all-cause and cardiovascular mortality independent of mean HbA1c. In contrast, non-fatal vascular events were mainly associated with sustained hyperglycaemia. Mean HbA1c and HbA1c variability appear to provide complementary prognostic information in older adults.

**Research Insights:** *What is currently known about this topic?:* HbA1c variability has been associated with mortality and cardiovascular outcomes. Additionally, low and high HbA1c levels may be associated with adverse outcomes.

*What is the key research question?:* Does HbA1c variability modify the prognostic significance of mean HbA1c in adults aged ≥75 years with T2DM?

*What is new?:* The highest mortality risk was observed among individuals with high variability combined with either low (<6.5%) or high (>8.0%) HbA1c levels. Non-fatal vascular outcomes were mainly related to sustained hyperglycaemia rather than glycaemic variability.

*How might this study influence clinical practice?:* HbA1c variability may complement mean HbA1c for risk assessment in very old adults with T2DM.

**Graphical Abstract:** 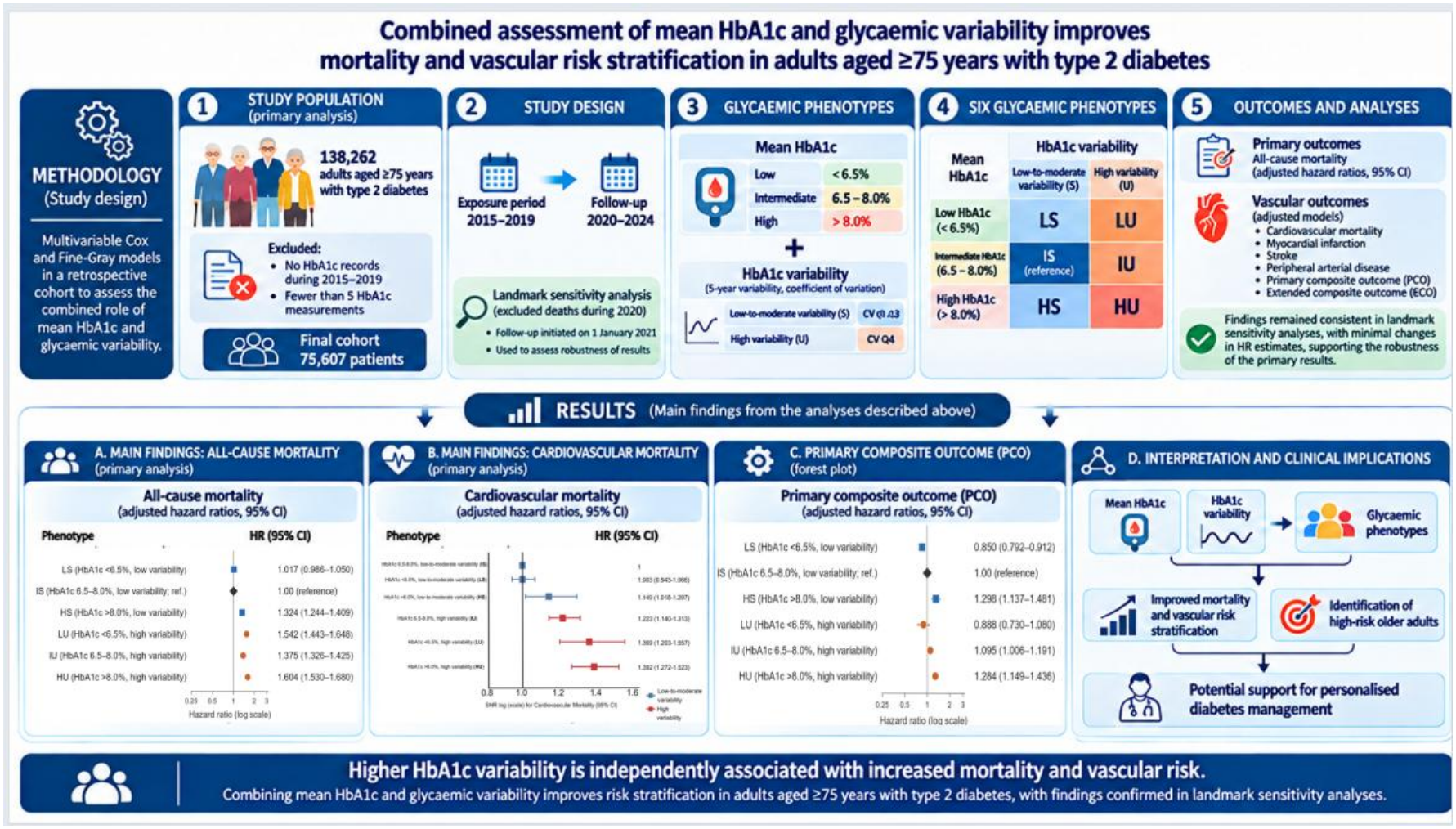

## Background

Diabetes is a highly prevalent chronic condition in older adults, affecting nearly 30% of individuals aged ≥65 years (1). The growing population of adults aged ≥75 years represents a particularly vulnerable subgroup characterized by a higher burden of diabetes-related complications, multimorbidity, functional impairment, and mortality (2).

Glycated haemoglobin (HbA1c) is the standard biomarker used for assessing long-term glycaemic control in T2DM, and treatment decisions have traditionally focused on achieving a target mean HbA1c. However, current guidelines recommend individualizing glycaemic targets according to overall health status. Targets are generally <7.0-7.5% in healthy older individuals and approximately <8.0%, or potentially higher, in those with frailty or complex medical conditions (3).

Nevertheless, mean HbA1c alone does not capture fluctuations in glycaemic exposure over time. Increasing evidence suggests that visit-to-visit HbA1c variability provides additional prognostic information beyond mean HbA1c. HbA1c variability may reflect fluctuations in glycaemic exposure, treatment instability, medication adherence, intercurrent illness, and vulnerability to hypoglycaemia, potentially contributing to adverse outcomes.

In adults aged >70 years with diabetes, Forbes et al. reported a graded association between greater HbA1c variability, assessed using the HbA1c Variability Score (HVS), and all-cause mortality (4). Similarly, Orsi et al. found that several measures of HbA1c variability were independently associated with mortality in patients with T2DM, even after accounting for mean HbA1c (5).

Further evidence comes from post hoc analyses of the Action to Control Cardiovascular Risk in Diabetes (ACCORD) trial, in which greater long-term visit-to-visit HbA1c variability was associated with increased all-cause mortality (6). Subsequent analyses have also suggested that the associations of intensive glycaemic treatment with cardiovascular events and mortality may vary according to the degree of HbA1c variability (7). In addition, previous studies have indicated that the prognostic significance of a given HbA1c level may differ according to the degree of glycaemic instability (8) (9) (10).

These findings may be particularly relevant in older adults, in whom glycaemic targets need to be individualized and both low and high HbA1c levels may be associated with adverse outcomes. However, it remains unclear whether the prognostic significance of HbA1c variability differs according to underlying HbA1c levels in adults aged ≥75 years with T2DM. Assessing mean HbA1c and HbA1c variability jointly through a phenotype-based approach may provide a more comprehensive assessment of glycaemic risk than either metric alone.

## Objective

This study aimed to evaluate the joint associations of mean HbA1c levels and HbA1c variability with all-cause mortality, cardiovascular mortality, vascular outcomes, and the primary and extended composite outcomes in adults aged ≥75 years with T2DM across six predefined glycaemic phenotypes.

## Materials and Methods

### Study Design and Data Sources

We conducted a retrospective cohort study within the Aged-Madrid Study using routinely collected electronic medical records (EMRs) from primary care practices operating with the AP-Madrid system. This network comprises 424 primary care practices and 3,881 general practitioners, providing population-wide coverage in Madrid (Spain). Mortality data were obtained through linkage with the national mortality registry of the Spanish National Statistics Institute (Instituto Nacional de Estadística, INE).

### Study Population and Assessment of Mean HbA1c and HbA1c Variability

The study population comprised all adults aged ≥75 years with T2DM and public health coverage in Madrid (Spain) who were alive on 1 January 2020 (n = 138,262). Individuals without HbA1c measurements recorded between 1 January 2015 and 31 December 2019 (n = 28,858) and those with fewer than five HbA1c measurements during this period were excluded to ensure a reliable assessment of long-term glycaemic exposure. Mean HbA1c and long-term glycaemic variability were calculated using all available HbA1c measurements obtained during the exposure period. Participants had a median of 10 HbA1c measurements (IQR, 7-13), and the final analytical cohort comprised 75,607 individuals (Figure 1).

**Figure 1.**
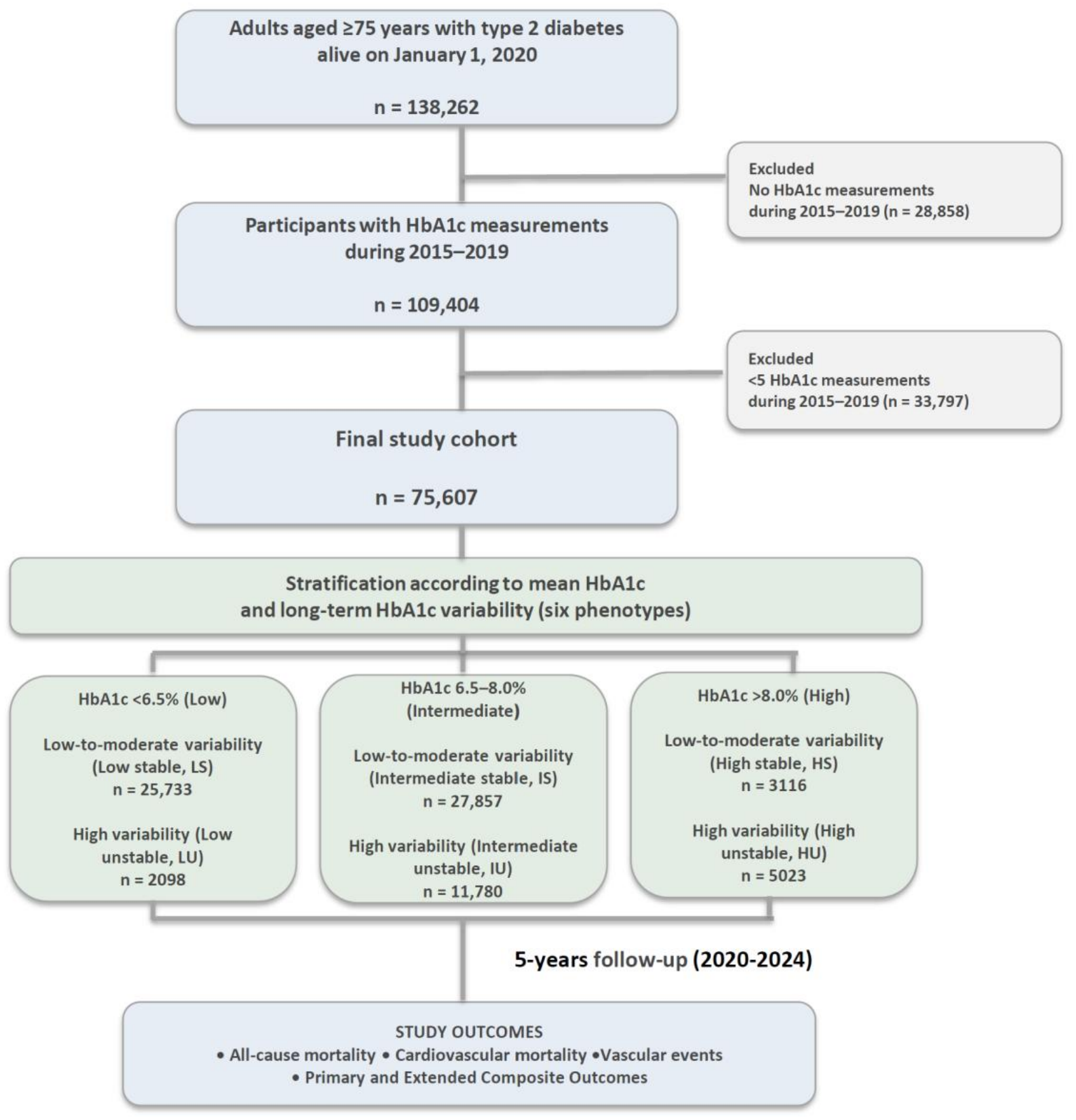
Flowchart of study population selection and classification according to combined mean HbA1c and HbA1c variability categories.

Mean HbA1c was categorized as <6.5%, 6.5-8.0%, or >8.0%. The 6.5% threshold corresponds to the established diagnostic criterion for diabetes, whereas 8.0% was selected as a clinically relevant upper threshold for glycaemic exposure in this older population. In adults aged ≥75 years, particularly those with substantial comorbidity or functional impairment, glycaemic targets are often individualized and less stringent than those recommended for younger or healthier adults (11). Accordingly, HbA1c levels up to approximately 8.0% may be considered clinically acceptable in selected patients (3) The >8.0% category was therefore used to identify individuals with higher long-term glycaemic exposure rather than failure to achieve a universal treatment target.

Long-term HbA1c variability was quantified using the coefficient of variation (CV), calculated as the standard deviation divided by the mean HbA1c and expressed as a percentage (CV = SD/mean × 100). For outcome analyses, high HbA1c variability was defined as a CV >8.547%, corresponding to values above the 75th percentile (i.e., the fourth quartile, Q4), whereas participants in the first three quartiles (Q1-Q3) were classified as having low-to-moderate variability, consistent with the approach adopted in previous studies (12).

### Definition of glycaemic phenotypes

Participants were assigned to one of six mutually exclusive glycaemic phenotypes defined by the cross-classification of mean HbA1c and visit-to-visit HbA1c variability during the exposure period. Mean HbA1c was categorized as low (<6.5%), intermediate (6.5-8.0%), or high (>8.0%), while HbA1c variability was classified as stable (low-to-moderate variability) or unstable (high variability) according to a predefined threshold. This approach generated six phenotypes: low stable (LS), low unstable (LU), intermediate stable (IS), intermediate unstable (IU), high stable (HS), and high unstable (HU) (Figure 2).

**Figure 2.**
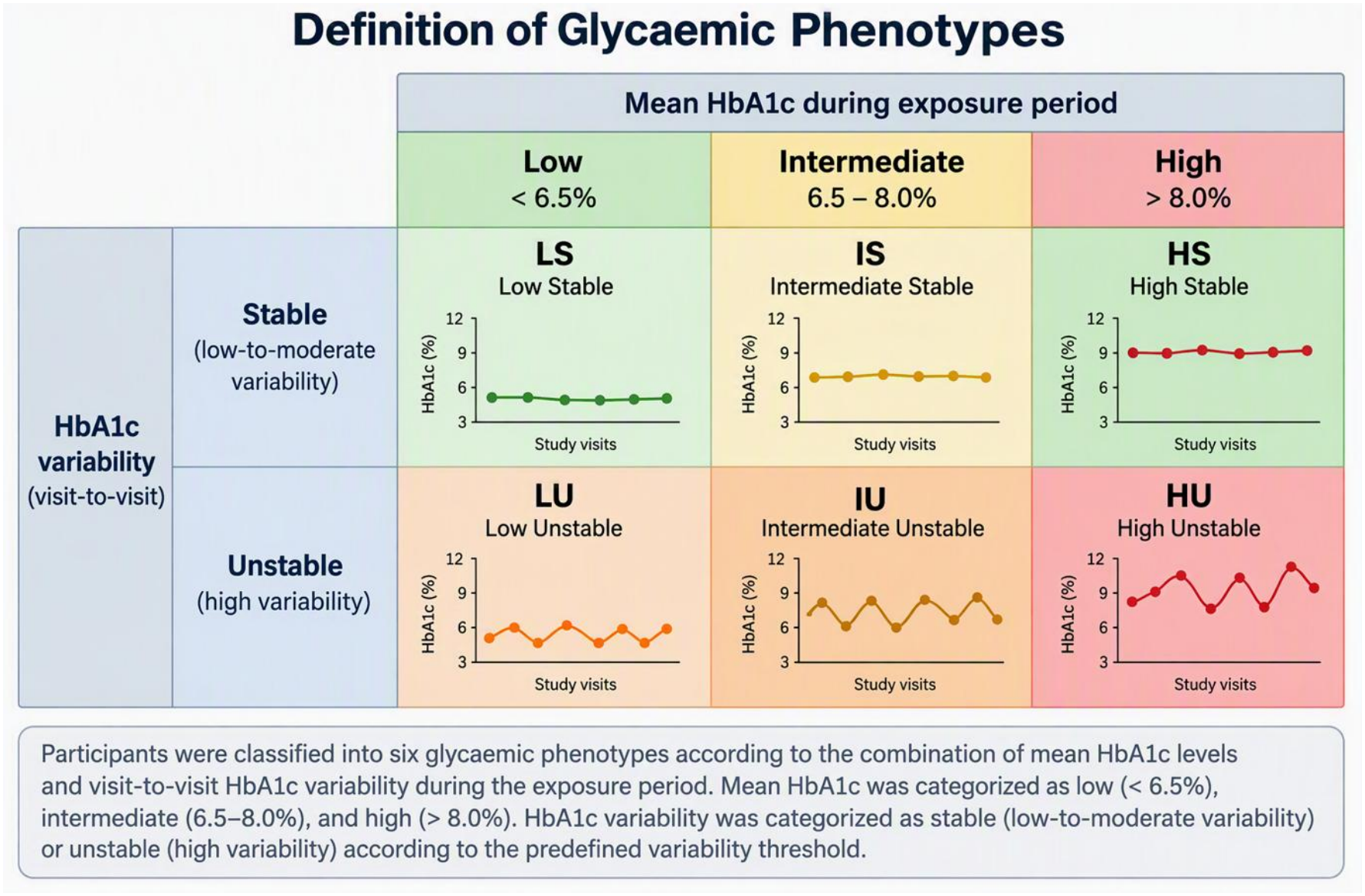
**Glycaemic phenotypes**

### Definition of Glycaemic Phenotypes

#### Follow-up and Outcomes

Participants were followed from 1 January 2020 to 31 December 2024. Follow-up time was accrued until the occurrence of the outcome of interest or the end of follow-up. Participants were censored at death or deregistration from the Madrid public healthcare system, as appropriate for each outcome. During follow-up, 1,978 non-fatal deregistrations were recorded, mainly owing to relocation to another autonomous community (n = 1,637); the remainder were due to administrative reasons, including expired healthcare cards and temporary resident status. For all-cause and cardiovascular mortality analyses, deregistration was not considered a censoring event because mortality data from the Spanish National Statistics Institute (INE) are available nationwide.

The study outcomes were all-cause mortality, cardiovascular mortality, and incident vascular events. Myocardial infarction, stroke and peripheral arterial disease were identified from routinely collected electronic medical records within the AP-Madrid system. The validity of these diagnoses has previously been established for clinical and epidemiological research (13).

In addition, two composite outcomes were evaluated. The primary composite outcome (PCO) comprised myocardial infarction, stroke and peripheral arterial disease. The extended composite outcome (ECO) comprised the PCO plus all-cause mortality.

Mortality outcomes were ascertained through linkage with the mortality registry of the INE using unique personal identifiers. The nationwide coverage of the INE registry ensured complete ascertainment of mortality outcomes, including among participants who migrated from Madrid to another Spanish region during follow-up. Cardiovascular mortality was defined as death with an underlying cause coded as ICD-10 I00-I99 (diseases of the circulatory system).

### Covariates

Baseline covariates included demographic, lifestyle, functional, socioeconomic, clinical, laboratory, anthropometric, and pharmacological characteristics. Demographic variables comprised age and sex, while lifestyle factors included smoking status and alcohol consumption. Functional status was assessed using the Barthel Index and categorized according to the degree of dependency. Socioeconomic status was assessed using the MEDEA deprivation index, a validated small-area measure of socioeconomic deprivation in Spain derived from census-based indicators of education, employment, and occupational social class.

Clinical comorbidities included dementia or Alzheimer’s disease, established cardiovascular disease, heart failure, atrial fibrillation, chronic kidney disease, hypertension, dyslipidaemia, and cancer. Laboratory and anthropometric variables included estimated glomerular filtration rate (eGFR), low-density lipoprotein (LDL) cholesterol, high-density lipoprotein (HDL) cholesterol, triglycerides, body mass index (BMI), fasting plasma glucose (FPG), and systolic and diastolic blood pressure.

Baseline medication use included aspirin, renin-angiotensin-aldosterone system inhibitors, statins, metformin, insulin, dipeptidyl peptidase-4 (DPP-4) inhibitors, sodium-glucose cotransporter-2 (SGLT2) inhibitors, beta-blockers, calcium channel blockers, and diuretics.

## Statistical Analysis

Baseline characteristics were summarized across the six glycaemic phenotypes defined by HbA1c categories and HbA1c variability. Continuous variables are presented as the means and standard deviations (SDs), and categorical variables are presented as frequencies and percentages.

Participants were followed from January 1, 2020, until the occurrence of the outcome of interest, death, deregistration for reasons other than death, or the end of follow-up (December 31, 2024), whichever occurred first. Crude rates of all-cause mortality, cardiovascular mortality, and vascular events were calculated for each of the six glycaemic phenotypes and expressed as events per 1,000 person-years, with exact Poisson 95% confidence intervals (CIs).

Time-to-event analyses were performed using Cox proportional hazards regression models to estimate hazard ratios (HRs) and 95% CIs for the associations between the six glycaemic phenotypes and all-cause mortality, cardiovascular mortality, myocardial infarction, stroke, peripheral arterial disease, and two composite outcomes: primary composite outcome (PCO), defined as the composite of myocardial infarction, stroke, and peripheral arterial disease; and extended composite outcome (ECO), defined as the composite of all-cause mortality and PCO. The group with a mean HbA1c of 6.5-8.0% and low-to-moderate HbA1c variability (Q1-Q3 of the coefficient of variation) was used as the reference category.

Multivariable models were adjusted for age, sex, socioeconomic deprivation (MEDEA index), smoking status, prior cardiovascular disease, dementia, heart failure, atrial fibrillation, chronic kidney disease, cancer, hypertension, dyslipidaemia, and use of aspirin, statins, renin-angiotensin-aldosterone system inhibitors, and SGLT2 inhibitors. The proportional hazards assumption was assessed with scaled Schoenfeld residuals and the Grambsch-Therneau test, with the HbA1c phenotype modelled as a categorical variable (Supplementary Figure S1). For all-cause mortality, the test for the phenotype term was statistically significant (χ² = 24.9, 5 df, p < 0.001). Departures were confined to the LU and IU phenotypes, whose hazard ratios were somewhat higher early in follow-up and attenuated over time while remaining above 1; the reported hazard ratios should therefore be interpreted as averages over the follow-up period. The landmark analysis starting on 1 January 2021 yielded similar estimates.

Multicollinearity was assessed using generalized variance inflation factors (GVIFs) for all variables in the model, including age and the HbA1c phenotype. All values were low (<1.3), indicating no evidence of relevant multicollinearity among the covariates included in the multivariable model (Supplementary Table S2).

Kaplan‒Meier methods were used to estimate cumulative event-free survival across the six glycaemic phenotypes, and differences between groups were assessed using the log-rank test.

For cardiovascular mortality, the competing-risk framework was addressed using two complementary approaches. First, Fine-Gray regression models were used to estimate subdistribution hazard ratios (SHRs), accounting for non-cardiovascular death as a competing event, and cumulative incidence functions were compared using Gray’s test. Second, cause-specific Cox proportional hazards models were fitted to estimate cause-specific hazard ratios (HRs), with non-cardiovascular deaths treated as censoring events at the time they occurred. The Fine-Gray model was used to assess the effect of glycaemic phenotypes on the cumulative incidence of cardiovascular death, whereas cause-specific Cox models were used to evaluate associations with the instantaneous risk of cardiovascular death among individuals still event-free.

A sensitivity analysis was conducted. Participants who died during the first year of follow-up (2020) were excluded to minimize the potential influence of severe underlying illness and reverse causation. A landmark approach was applied by redefining the start of follow-up as 1 January 2021.

All statistical analyses were performed using SPSS version 25.0 (IBM Corp., Armonk, NY, USA) and R version 4.5.2 (R Foundation for Statistical Computing, Vienna, Austria), including survival::finegray(), survival::coxph() and cmprsk::cuminc() functions. A two-sided *P* value <0.05 was considered statistically significant.

## Missing Data

Missingness was quantified for each study variable. The highest proportions of missing data were observed for the Barthel Index (54.9%), body mass index (BMI; 54.0%), blood pressure (50.1%), albuminuria (26.8%), and estimated glomerular filtration rate (eGFR; 15.0%). Descriptive analyses were based on available observations, and the number of missing values was reported for each variable. No imputation was performed. The Barthel Index, BMI, albuminuria, and eGFR were excluded from the multivariable adjustment set due to incomplete data availability. Chronic kidney disease was included as a separate clinical covariate rather than being used as a surrogate for albuminuria or eGFR. Given the extent and pattern of missingness, no assumption of missing at random (MAR) was made.

## Reporting guidelines

This study was reported in accordance with the STROBE (Strengthening the Reporting of Observational Studies in Epidemiology) guidelines (14). The completed STROBE checklist is provided in Supplementary Table S1.

## Results

### Study Population and Baseline Characteristics

The final analytical cohort included 75,607 adults aged ≥75 years with T2DM. Baseline clinical, sociodemographic, and treatment characteristics are shown in Table 1.

**Table 1.** Baseline characteristics of the study participants

| **Characteristics** | **Overall cohort (N= 75,607)** | **Missing, n (%)** |
|---|---|---|
| **Sex female,** n (%) | 43,648 (57.7) |  |
| **Age**, *years* mean (SD) | 82.73 (5.3) |  |
| **Age group,** n (%) |  |  |
| 75-84 y | 51,042 (67.5) |  |
| 85-94 y | 23,227 (30.7) |  |
| ≥95 y | 1338 (1.8) |  |
| **Tobacco use**, n (%) | 4594 (6.1) |  |
| **Alcohol consumption**, n (%) | 1068 (1.4) |  |
| **Barthel Index categories**, n (%) |  | 41,472 (54.9) |
| Total dependency | 1141 (3.3) |  |
| Severe dependency | 1151 (3.4) |  |
| Moderate dependency | 2782 (8.1) |  |
| Slight dependency | 29,061 (85.1) |  |
| **Deprivation index (MEDEA)**, mean (SD) | 0.161 (0.94) |  |
| **Dementia (Alzheimer)**, n (%) | 5713 (7.6) |  |
| **Cardiovascular disease**, n (%) | 14,139 (18.7) |  |
| **Heart failure**, n (%) | 6394 (8.5) |  |
| **Atrial fibrillation**, n (%) | 12,339 (16.3) |  |
| **Chronic kidney disease**, n (%) | 7394 (9.8) |  |
| **eGFR**, *mL/min/1.73 m<sup>2</sup>* mean (SD) | 66.61 (17.2) | 11,367 (15.0) |
| **Albuminuria,** *mg/L* mean (SD) | 28.99 (78.9) | 20,283 (26.8) |
| **Hypertension**, n (%) | 61,642 (81.5) |  |
| **Dyslipidaemia**, n (%) | 49,953 (66.1) |  |
| **Total cholesterol,** *mg/dl* mean (SD) | 164.68 (35.2) | 11 (0.0) |
| **LDL cholesterol**, *mg/dl* mean (SD) | 89.41 (29.1) | 1181 (1.6) |
| **HDL cholesterol**, *mg/dl* mean (SD) | 50.25 (13.4) | 1126 (1.5) |
| **Triglycerides**, *mg/dl* mean (SD) | 132.37 (64.3) | 57 (0.1) |
| **BMI**, *kg/m<sup>2</sup>* mean (SD) | 28.57 (4.8) | 40,799 (54.0) |
| **FPG**, *mg/dl* mean (SD) | 127.69 (37.6) | 5 (0.0) |
| **SBP**, *mmHg* mean (SD) | 132.65 (15.6) | 37,894 (50.1) |
| **DBP**, *mmHg* mean (SD) | 71.72 (9.4) | 37,894 (50.1) |
| **Cancer**, n (%) | 15,292 (20.2) |  |
| **Aspirin**, n (%) | 29,030 (38.4) |  |
| **RAAS inhibitors**, n (%) | 54,766 (72.4) |  |
| **Statins**, n (%) | 53,090 (70.2) |  |
| **DPP-4 inhibitors**, n (%) | 31,868 (42.1) |  |
| **SGLT2 inhibitors,** n (%) | 5871 (7.8) |  |
| **Insulin**, n (%) | 18,693 (24.7) |  |
| **Metformin**, n (%) | 53,359 (70.6) |  |
| **Beta-blockers**, n (%) | 21,690 (28.7) |  |
| **Calcium antagonists**, n (%) | 26,685 (35.3) |  |
| **Diuretics**, n (%) | 44,479 (58.8) |  |

Biochemical variables, BMI, and blood pressure correspond to the most recent measurements recorded between 2015 and 2019.

Participants were categorized into six mutually exclusive glycaemic phenotypes according to mean HbA1c level and long-term HbA1c variability. The majority of participants belonged to the low-to-moderate variability groups, particularly those with mean HbA1c 6.5-8.0% (n = 27,857) and <6.5% (n = 25,733). In the high-variability category, 2,098 participants had a mean HbA1c <6.5%, 11,780 had a mean HbA1c of 6.5-8.0%, and 5,023 had a mean HbA1c >8.0%.

Baseline characteristics differed across the six glycaemic phenotypes (Table 2). Although most demographic differences were small in magnitude, participants with higher HbA1c variability generally showed a less favourable clinical profile, including higher prevalences of cardiovascular disease, heart failure, chronic kidney disease, dementia, and functional dependence. This pattern was less apparent among participants with a mean HbA1c >8.0%, in whom the burden of comorbidity was broadly similar irrespective of variability status.

**Table 2.** Baseline characteristics of study participants according to six mutually exclusive HbA1c phenotypes defined by mean HbA1c level and HbA1c variability: low stable (LS), intermediate stable (IS), high stable (HS), low unstable (LU), intermediate unstable (IU), and high unstable (HU).

|  | **HbA1c 6.5-8.0%, Low-to-moderate variability (IS)** | **HbA1c 6.5-8.0%, high variability (IU)** | **HbA1c <6.5%, Low-to-moderate variability (LS)** | **HbA1c <6.5%, high variability (LU)** | **HbA1c >8.0%, Low-to-moderate variability (HS)** | **HbA1c >8.0%, high variability (HU)** | **p value** | **Effect Size** |
|---|---|---|---|---|---|---|---|---|
| **N** | 27,857 | 11,780 | 25,733 | 2098 | 3116 | 5023 |  |  |
| **Sex female,** n (%) | 16,057 (57.6) | 6580 (55.9) | 14,946 (58.1) | 1137 (54.2) | 1938 (62.2) | 2990 (59.5) | <0.001 | 0.028 |
| **Age**, *years* mean (SD) | 82.47 (5.19) | 83.00 (5.39) | 82.75 (5.35) | 83.25 (5.65) | 82.79 (5.21) | 83.14 (5.41) | <0.001 | 0.002 |
| **Age group,** n (%) |  |  |  |  |  |  | <0.001 | 0.031 |
| 75-84 y | 19,345 (69.4) | 7668 (65.1) | 17,388 (67.6) | 1311 (62.5) | 2083 (66.8) | 3247 (64.6) |  |  |
| 85-94 y | 8117 (29.1) | 3896 (33.1) | 7836 (30.5) | 730 (34.8) | 977 (31.4) | 1671 (33.3) |  |  |
| ≥95 y | 395 (1.4) | 216 (1.8) | 509 (2.0) | 57 (2.7) | 56 (1.8) | 105 (2.1) |  |  |
| **Tobacco use**, n (%) | 1586 (5.7) | 842 (7.1) | 1544 (6.0) | 122 (5.8) | 167 (5.4) | 333 (6.6) | <0.001 | 0.022 |
| **Alcohol consumption**, n (%) | 271 (1.0) | 197 (1.7) | 443 (1.7) | 55 (2.6) | 25 (0.8) | 77 (1.5) | <0.001 | 0.035 |
| **Barthel Index categories**, n/N' (%) |  |  |  |  |  |  | <0.001 | 0.051 |
| Total dependency | 315/11,688 (2.7) | 250/5980 (4.2) | 370/11,159 (3.3) | 55/1119 (4.9) | 51/1499 (3.4) | 100/2690 (3.7) |  |  |
| Severe dependency | 294/11,688 (2.5) | 258/5980 (4.3) | 384/11,159 (3.4) | 77/1119 (6.9) | 43/1499 (2.9) | 95/2690 (3.5) |  |  |
| Moderate dependency | 755/11,688 (6.5) | 578/5980 (9.7) | 932/11,159 (8.4) | 150/1119 (13.4) | 108/1499 (7.2) | 259/2690 (9.6) |  |  |
| Slight dependency | 10,324/11,688 (88.3) | 4894/5980 (81.8) | 9473/11,159 (84.9) | 837/1119 (74.8) | 1297/1499 (86.5) | 2236/2690 (83.1) |  |  |
| **Deprivation index (MEDEA)**, mean (SD) | 0.167 (0.93) | 0.187 (0.95) | 0.126 (0.93) | 0.100 (0.95) | 0.257 (0.91) | 0.210 (0.94) | <0.001 | 0.001 |
| **Dementia (Alzheimer)**, n (%) | 1581 (5.7) | 1234 (10.5) | 1900 (7.4) | 259 (12.3) | 199 (6.4) | 540 (10.8) | <0.001 | 0.076 |
| **Cardiovascular disease**, n (%) | 4990 (17.9) | 2532 (21.5) | 4236 (16.5) | 468 (22.3) | 720 (23.1) | 1193 (23.8) | <0.001 | 0.063 |
| **Heart failure**, n (%) | 2033 (7.3) | 1307 (11.1) | 1880 (7.3) | 244 (11.6) | 308 (9.9) | 622 (12.4) | <0.001 | 0.066 |
| **Atrial fibrillation**, n (%) | 4159 (14.9) | 2144 (18.2) | 4166 (16.2) | 500 (23.8) | 498 (16.0) | 872 (17.4) | <0.001 | 0.046 |
| **Chronic kidney disease**, n (%) | 2373 (8.5) | 1426 (12.1) | 2446 (9.5) | 265 (12.6) | 292 (9.4) | 592 (11.8) | <0.001 | 0.047 |
| **eGFR**, *mL/min/1.73 m<sup>2</sup>* mean (SD) | 67.80 (16.4) | 64.84 (18.2) | 67.16 (16.8) | 64.30 (19.0) | 65.08 (17.8) | 63.42 (18.4) | <0.001 | 0.007 |
| **Hypertension**, n (%) | 22,543 (80.9) | 9626 (81.7) | 21,197 (82.4) | 1724 (82.2) | 2528 (81.1) | 4024 (80.1) | <0.001 | 0.019 |
| **Dyslipidaemia**, n (%) | 18,727 (67.2) | 7565 (64.2) | 17,109 (66.5) | 1290 (61.5) | 2027 (65.1) | 3235 (64.4) | <0.001 | 0.029 |
| **LDL cholesterol**, *mg/dl* mean (SD) | 88.41 (28.3) | 86.62 (29.8) | 92.64 (28.8) | 86.74 (31.3) | 86.73 (29.1) | 87.81 (31.3) | <0.001 | 0.007 |
| **HDL cholesterol**, *mg/dl* mean (SD) | 50.56 (13.0) | 47.39 (12.8) | 52.38 (13.8) | 47.22 (13.3) | 48.70 (13.0) | 46.67 (12.6) | <0.001 | 0.023 |
| **Triglycerides**, *mg/dl* mean (SD) | 132.14 (61.9) | 141.65 (71.0) | 123.36 (56.9) | 134.35 (69.1) | 143.45 (71.9) | 150.26 (79.8) | <0.001 | 0.016 |
| **BMI**, *kg/m<sup>2</sup>* mean (SD) | 28.46 (4.6) | 28.62 (5.0) | 28.55 (4.8) | 28.12 (4.7) | 29.00 (4.7) | 29.09 (5.1) | <0.001 | 0.002 |
| **FPG**, *mg/dl* mean (SD) | 132.19 (30.3) | 135.96 (45.6) | 111.58 (21.4) | 114.04 (34.5) | 152.56 (52.2) | 156.11 (62.9) | <0.001 | 0.135 |
| **SBP**, *mmHg* mean (SD) | 133.02 (15.3) | 132.36 (16.1) | 132.24 (15.4) | 131.13 (15.7) | 134.00 (16.1) | 133.17 (17.1) | <0.001 | 0.001 |
| **DBP**, *mmHg* mean (SD) | 71.73 (9.1) | 71.33 (9.5) | 72.02 (9.3) | 71.14 (9.9) | 71.18 (9.3) | 71.56 (10.0) | <0.001 | 0.001 |
| **Cancer**, n (%) | 5556 (19.9) | 2490 (21.1) | 5215 (20.3) | 440 (21.0) | 598 (19.2) | 993 (19.8) | 0.053 | 0.012 |
| **Aspirin**, n (%) | 10,927 (39.2) | 4824 (41.0) | 8732 (33.9) | 784 (37.4) | 1512 (48.5) | 2251 (44.8) | <0.001 | 0.080 |
| **RAAS inhibitors**, n (%) | 20,570 (73.8) | 8399 (71.3) | 18,403 (71.5) | 1393 (66.4) | 2381 (76.4) | 3620 (72.1) | <0.001 | 0.038 |
| **Statins**, n (%) | 20,521 (73.7) | 8140 (69.1) | 17,172 (66.7) | 1243 (59.2) | 2390 (76.7) | 3624 (72.1) | <0.001 | 0.082 |
| **DPP-4 inhibitors**, n (%) | 13,337 (47.9) | 7197 (61.1) | 5350 (20.8) | 821 (39.1) | 1894 (60.8) | 3269 (65.1) | <0.001 | 0.334 |
| **SGLT2 inhibitors,** n (%) | 2485 (8.9) | 1319 (11.2) | 614 (2.4) | 85 (4.1) | 571 (18.3) | 797 (15.9) | <0.001 | 0.173 |
| **Insulin**, n (%) | 6400 (23.0) | 4657 (39.5) | 1177 (4.6) | 385 (18.4) | 2431 (78.0) | 3643 (72.5) | <0.001 | 0.488 |
| **Metformin**, n (%) | 21,641 (77.7) | 8254 (70.1) | 16,924 (65.8) | 1328 (63.3) | 1999 (64.2) | 3213 (64.0) | <0.001 | 0.125 |
| **Beta-blockers**, n (%) | 7983 (28.7) | 3496 (29.7) | 7136 (27.7) | 679 (32.4) | 931 (29.9) | 1465 (29.2) | <0.001 | 0.021 |
| **Calcium antagonists**, n (%) | 9955 (35.7) | 4191 (35.6) | 8822 (34.3) | 750 (35.7) | 1156 (37.1) | 1811 (36.1) | 0.001 | 0.016 |
| **Diuretics**, n (%) | 16,305 (58.5) | 7077 (60.1) | 14,903 (57.9) | 1244 (59.3) | 1885 (60.5) | 3085 (61.0) | <0.001 | 0.020 |

**N,** total number of participants in each group; **N′,** total number of participants with available data**; L,** low HbA1c (<6.5%); **I,** intermediate HbA1c (6.5-8.0%); **H**, high HbA1c (>8.0%); **S**, stable (low-to-moderate HbA1c variability, coefficient of variation [CV] quartiles Q1-Q3); **U**, unstable (high HbA1c variability, CV quartile Q4). **Barthel Index**, measure of functional independence in activities of daily living; **MEDEA**, area-level socioeconomic deprivation index based on census tract indicators, with higher values indicating greater socioeconomic deprivation; **cardiovascular disease**, history of myocardial infarction, stroke, or peripheral artery disease; **eGFR**, estimated glomerular filtration rate; **BMI**, body mass index; **FPG,** fasting plasma glucose; **SBP**, systolic blood pressure; **DBP**, diastolic blood pressure; **RAAS,** renin-angiotensin-aldosterone system**; DPP-4**, dipeptidyl peptidase-4 inhibitor**; SGLT2**, sodium-glucose cotransporter-2 inhibitor. Comparisons across phenotypes were performed using Pearson's χ<sup>2</sup> test for categorical variables and one-way ANOVA for continuous variables. Effect size was expressed as **Cramér's V** for categorical variables and **eta-squared (η<sup>2</sup>)** for continuous variables. For Cramér's V, values of 0.10, 0.30, and 0.50 indicate small, moderate, and large effect sizes, respectively. For η<sup>2</sup>, values of 0.01, 0.06, and 0.14 indicate small, moderate, and large effect sizes, respectively.

Among continuous variables, fasting plasma glucose showed the largest between-group difference (η² = 0.135) and increased with higher mean HbA1c categories. The most pronounced differences across glycaemic phenotypes were observed for glucose-lowering therapy, particularly insulin use (Cramér’s V = 0.488) and DPP-4 inhibitor use (V = 0.334). Insulin use increased with mean HbA1c and, within the <6.5% and 6.5–8.0% categories, was more frequent with high variability, reaching 78.0% among participants with mean HbA1c >8.0% and low variability and 72.5% among those with mean HbA1c >8.0% and high variability.

### Incidence Rates of Clinical Outcomes

During the 5-year follow-up period, 24,942 deaths, 2,606 strokes, 954 myocardial infarctions, and 1,300 peripheral artery disease events were recorded. The corresponding crude incidence rates were 80.28, 8.64, 3.13, and 4.28 events per 1,000 person-years, respectively. In addition, 4,701 PCO and 27,406 ECO events occurred, corresponding to crude incidence rates of 15.80 and 92.12 per 1,000 person-years, respectively.

Crude event rates varied across the six glycaemic phenotypes. For all-cause mortality, the lowest rate was observed among participants with a mean HbA1c of 6.5–8.0% and low-to-moderate variability (66.68 per 1,000 person-years), whereas substantially higher rates were observed in the high-variability groups, reaching 130.48 per 1,000 person-years among participants with a mean HbA1c <6.5% and high variability and 122.69 per 1,000 person-years among those with a mean HbA1c >8.0% and high variability (Table 3).

**Table 3.** Crude all-cause mortality rates per 1000 person-years stratified by mean HbA1c level and HbA1c variability

| **HbA1c category and variability group** | **N** | **Number of deaths** | **Person-years** | **Mortality rate per 1000 p-y** | **95% CI** |
|---|---|---|---|---|---|
| **Overall** | 75,607 | 24,942 | 310,677 | 80.28 | 79.29-81.29 |
| **Low-to-moderate variability (Stable)** |  |  |  |  |  |
| HbA1c <6.5 (**LS**) | 25,733 | 7797 | 107,836 | 72.30 | 70.71-73.93 |
| HbA1c 6.5-8.0 (**IS**) | 27,857 | 7925 | 118,845 | 66.68 | 65.22-68.17 |
| HbA1c >8.0 (**HS**) | 3116 | 1136 | 12,461 | 91.16 | 85.94-96.62 |
| **High variability (Unstable)** |  |  |  |  |  |
| HbA1c <6.5 (**LU**) | 2098 | 986 | 7557 | 130.48 | 122.46-138.88 |
| HbA1c 6.5-8.0 (**IU**) | 11,780 | 4811 | 45,338 | 106.11 | 103.14-109.16 |
| HbA1c >8.0 (**HU**) | 5023 | 2287 | 18,640 | 122.69 | 117.72-127.83 |

**HbA1c**, glycated haemoglobin; **CI**, confidence interval; **p-y**, person-years; **LS**, low HbA1c/stable variability; **IS**, intermediate HbA1c/stable variability; **HS**, high HbA1c/stable variability; **LU**, low HbA1c/unstable variability; **IU**, intermediate HbA1c/unstable variability; **HU**, high HbA1c/unstable variability.

Kaplan‒Meier curves demonstrated a clear and progressive separation among glycaemic phenotypes (log-rank p < 0.001) (Figure 3). Across all phenotypes, mortality increased markedly during the first six months of 2020, coinciding with the first wave of the COVID-19 pandemic. Overall, participants with high HbA1c variability consistently exhibited lower survival probabilities than those with low variability, regardless of mean HbA1c levels, underscoring the prognostic importance of glycaemic stability. The most favourable survival profile was observed in the phenotype characterized by HbA1c 6.5-8.0% and low HbA1c variability. In contrast, the poorest survival was observed among participants with HbA1c <6.5% and high variability, followed by those with HbA1c >8.0% and high variability. Notably, among individuals with HbA1c <6.5%, those with high variability experienced substantially poorer survival than their counterparts with low variability. These visual findings are consistent with the crude incidence rates and the results of the multivariable Cox regression analyses.

**Figure 3.**
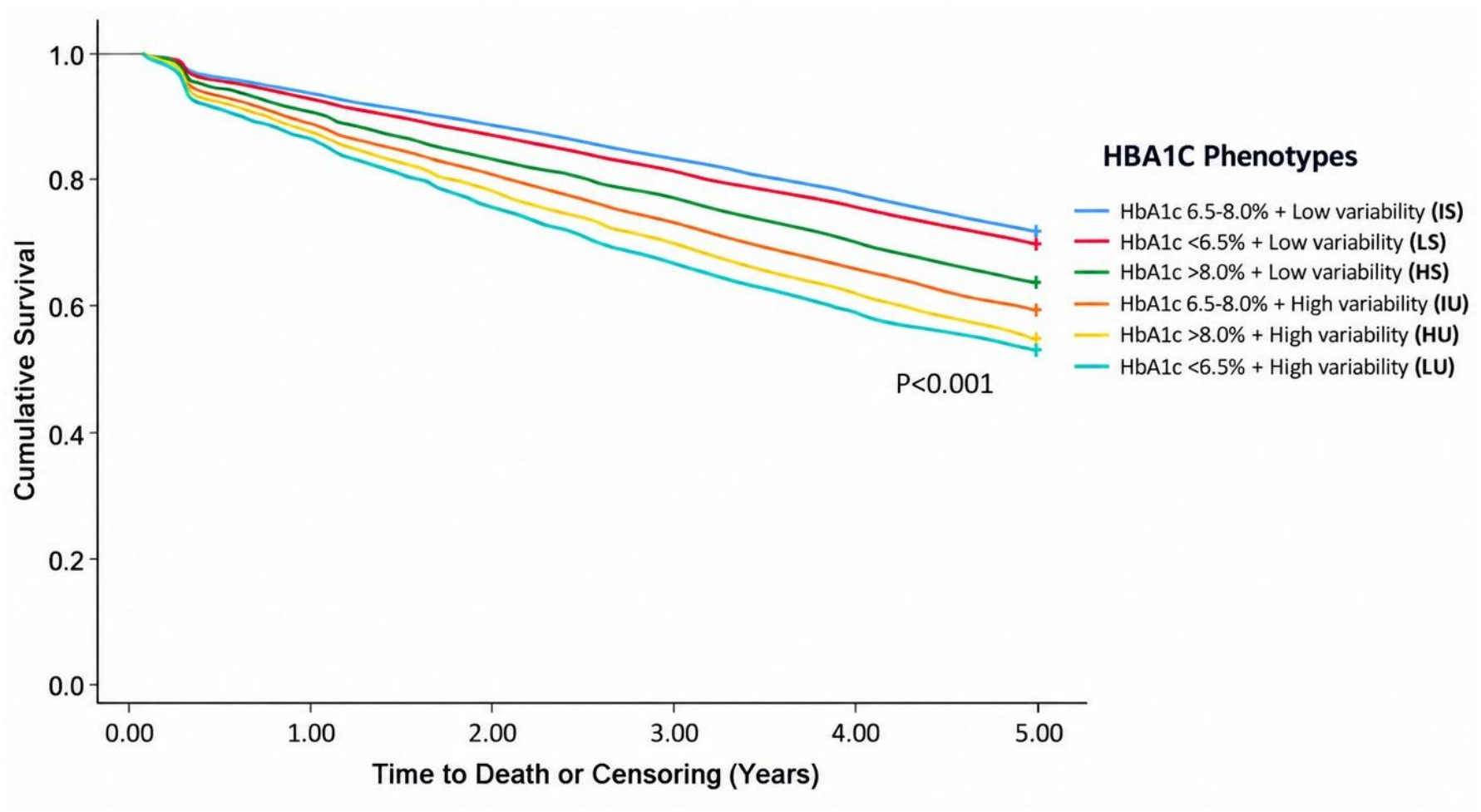
Kaplan‒Meier estimates of all-cause survival according to six mutually exclusive HbA1c phenotypes defined by mean HbA1c level and HbA1c variability Participants were classified into six groups based on mean HbA1c (<6.5%, 6.5-8.0%, and >8.0%) and HbA1c variability (low-to-moderate or high). Survival differed significantly across groups (log-rank p<0.001), with the most favourable survival observed among participants with HbA1c 6.5-8.0% and low-to-moderate variability (intermediate stable, IS).

A broadly similar pattern was observed for the composite cardiovascular outcome. PCO rates ranged from 13.18 per 1,000 person-years in the HbA1c <6.5%/low-to-moderate variability group to 21.64 per 1,000 person-years in participants with HbA1c >8.0% and low-to-moderate variability, with similarly high rates observed among those with HbA1c >8.0% and high variability (21.44 per 1,000 person-years) (Table 4). For ECO, the lowest crude rate was observed in the HbA1c 6.5-8.0%/low-to-moderate variability group (78.42 per 1,000 person-years), whereas participants with high HbA1c variability consistently exhibited higher rates, ranging from 119.67 to 141.15 per 1,000 person-years across the three high-variability phenotypes (Table 5). Incidence rates for myocardial infarction, stroke and peripheral artery disease are shown in Supplementary Tables S4-S6.

### Adjusted HbA1c Phenotype Associations With Clinical Outcomes

Compared with the reference group (HbA1c 6.5%-8.0% with low-to-moderate variability), both elevated HbA1c levels and high HbA1c variability were associated with an increased risk of adverse clinical outcomes over the 5-year follow-up period (Figure 4).

**Figure 4.**
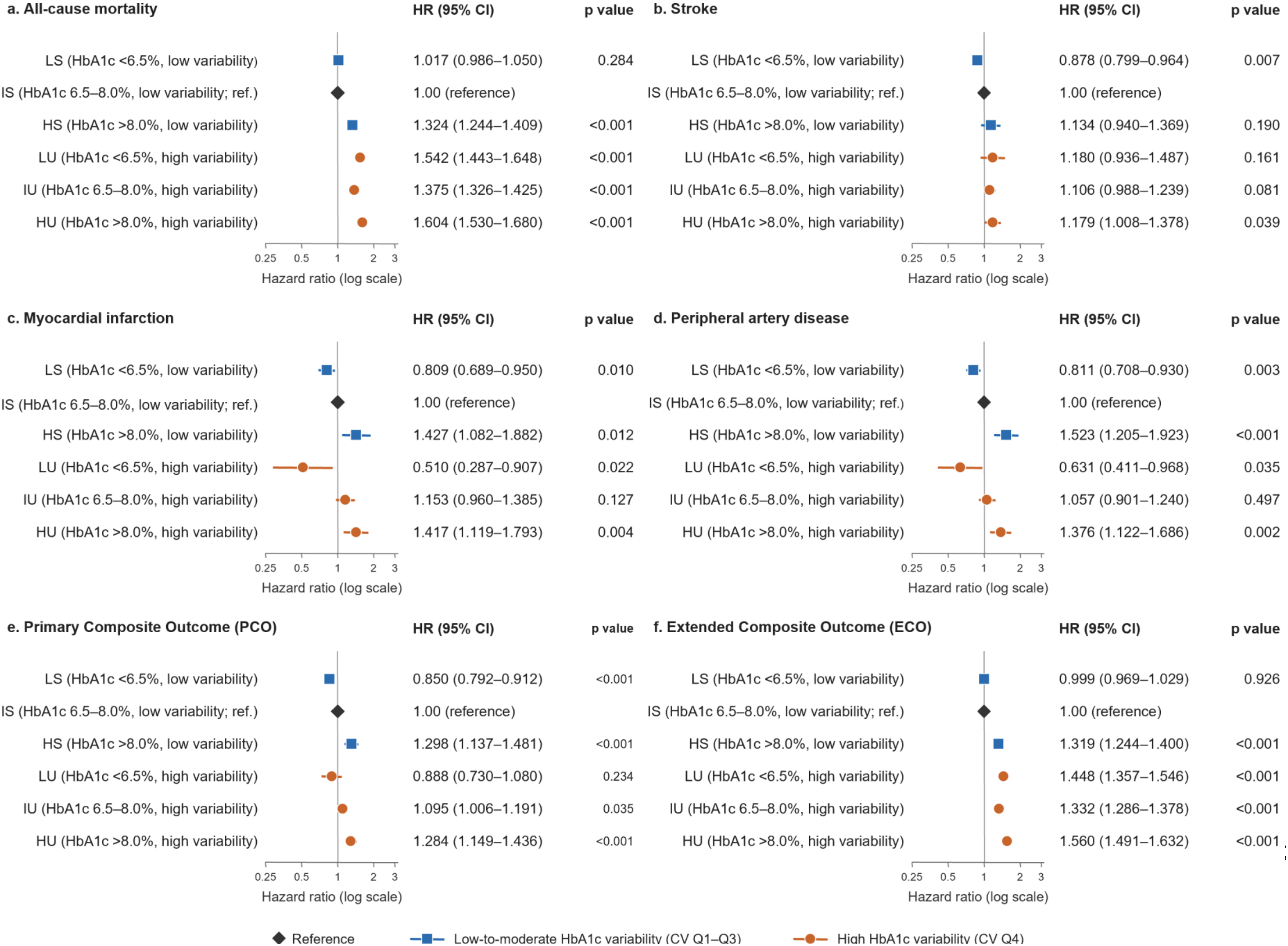
**Adjusted hazard ratios (HR) for mortality and vascular outcomes across categories of mean HbA1c and HbA1c variability during a 5-year follow-up period.** PCO: myocardial infarction, stroke or peripheral artery disease. ECO: PCO or all-cause death. Phenotypes: L/I/H = mean HbA1c <6.5%, 6.5–8.0%, >8.0%, respectively; S = stable (low-to-moderate variability, HbA1c CV Q1–Q3); U = unstable (high variability, HbA1c CV Q4). Mean HbA1c was calculated from all available HbA1c measurements obtained between 2015 and 2019 in individuals with at least five HbA1c determinations. Hazard ratios were adjusted for age, sex, socioeconomic deprivation, smoking status, prior cardiovascular disease, dementia, heart failure, atrial fibrillation, chronic kidney disease, cancer, hypertension, dyslipidaemia, and use of aspirin, statins, RAAS inhibitors and SGLT2 inhibitors.

**Table 4.** Crude PCO rates per 1000 person-years stratified by mean HbA1c level and HbA1c variability

| **HbA1c category and variability group** | **N** | **Number of PCO** | **Person-years** | **PCO rate per 1000 p-y** | **95% CI** |
|---|---|---|---|---|---|
| **Overall** | 75,607 | 4701 | 297,518 | 15.80 | 15.35-16.26 |
| **Low-to-moderate variability (Stable)** |  |  |  |  |  |
| HbA1c <6.5 (**LS**) | 25,733 | 1369 | 103,831 | 13.18 | 12.50-13.90 |
| HbA1c 6.5-8.0 (**IS**) | 27,857 | 1806 | 113,727 | 15.88 | 15.16-16.63 |
| HbA1c >8.0 (**HS**) | 3116 | 255 | 11,782 | 21.64 | 19.07-24.47 |
| **High variability (Unstable)** |  |  |  |  |  |
| HbA1c <6.5 (**LU**) | 2098 | 107 | 7255 | 14.75 | 12.09-17.82 |
| HbA1c 6.5-8.0 (**IU**) | 11,780 | 786 | 43,292 | 18.16 | 16.91-19.47 |
| HbA1c >8.0 (**HU**) | 5023 | 378 | 17,631 | 21.44 | 19.33-23.71 |

**HbA1c**, glycated haemoglobin; **CI**, confidence interval; **p-y**, person-years; **LS**, low HbA1c/stable variability; **IS**, intermediate HbA1c/stable variability; **HS**, high HbA1c/stable variability; **LU**, low HbA1c/unstable variability; **IU**, intermediate HbA1c/unstable variability; **HU**, high HbA1c/unstable variability.

**Table 5.** Crude incidence rates of the extended composite outcome (ECO) according to mean HbA1c level and HbA1c variability.

| **HbA1c category and variability group** | **N** | **Number of ECO events** | **Person-years** | **ECO rate per 1000 p-y** | **95% CI** |
|---|---|---|---|---|---|
| **Overall** | 75,607 | 27,406 | 297,518 | 92.12 | 91.03-93.21 |
| **Low-to-moderate variability (Stable)** |  |  |  |  |  |
| HbA1c <6.5 (**LS**) | 25,733 | 8561 | 103,831 | 82.45 | 80.71-84.22 |
| HbA1c 6.5-8.0 (**IS**) | 27,857 | 8919 | 113,727 | 78.42 | 76.81-80.07 |
| HbA1c >8.0 (**HS**) | 3116 | 1265 | 11,782 | 107.37 | 101.53-113.45 |
| **High variability (Unstable)** |  |  |  |  |  |
| HbA1c <6.5 (**LU**) | 2098 | 1024 | 7255 | 141.15 | 132.64-150.07 |
| HbA1c 6.5-8.0 (**IU**) | 11,780 | 5181 | 43,292 | 119.67 | 116.44-122.98 |
| HbA1c >8.0 (**HU**) | 5023 | 2456 | 17,631 | 139.30 | 133.84-144.92 |

**ECO**, Extended Composite Outcome: first occurrence of stroke, myocardial infarction, peripheral artery disease or all-cause death. Follow-up from 1 January 2020 to the first ECO event, deregistration from the health system for reasons other than death, or 31 December 2024, whichever came first. **HbA1c**, glycated haemoglobin; **CI**, confidence interval; **p-y**, person-years; **LS**, low HbA1c/stable variability; **IS**, intermediate HbA1c/stable variability; **HS**, high HbA1c/stable variability; **LU**, low HbA1c/unstable variability; **IU**, intermediate HbA1c/unstable variability; **HU**, high HbA1c/unstable variability.

For all-cause mortality, a clear gradient in mortality hazard was observed across HbA1c phenotypes. Participants with HbA1c >8.0% and low-to-moderate variability were associated with a 32% higher mortality hazard (HR 1.324, 95% CI 1.244-1.409; p<0.001), while high variability was independently associated with increased mortality even among those with HbA1c values within the target range (HR 1.375, 95% CI 1.326-1.425; p<0.001). The strongest associations with mortality were observed in individuals with high variability combined with HbA1c >8.0% (HR 1.604, 95% CI 1.530-1.680; p<0.001) and HbA1c <6.5% (HR 1.542, 95% CI 1.443-1.648; p<0.001).

Regarding stroke, the associations were weaker. HbA1c <6.5% with low-to-moderate variability was associated with a lower risk (HR 0.878, 95% CI 0.799-0.964; p=0.007), whereas HbA1c >8.0% with high variability was associated with a higher risk (HR 1.179, 95% CI 1.008-1.378; p=0.039). No significant associations were observed for the remaining HbA1c phenotypes.

For myocardial infarction, HbA1c >8.0% was significantly associated with myocardial infarction regardless of variability status (low-to-moderate variability: HR 1.427, 95% CI 1.082-1.882; p=0.012; high variability: HR 1.417, 95% CI 1.119-1.793; p=0.004). In contrast, HbA1c <6.5% was associated with a lower hazard of myocardial infarction in both the low-to-moderate variability group (HR 0.809, 95% CI 0.689-0.950; p=0.010) and the high-variability group (HR 0.510, 95% CI 0.287-0.907; p=0.022).

For peripheral artery disease, the observed associations were primarily driven by mean HbA1c levels. HbA1c >8.0% was associated with a higher risk of peripheral artery disease in both the low-to-moderate variability group (HR 1.523, 95% CI 1.205-1.923; p<0.001) and the high-variability group (HR 1.376, 95% CI 1.122-1.686; p=0.002). Conversely, HbA1c <6.5% was associated with a lower hazard of peripheral artery disease in both the low-to-moderate variability group (HR 0.811, 95% CI 0.708-0.930; p=0.003) and the high-variability group (HR 0.631, 95% CI 0.411-0.968; p=0.035). High variability within the 6.5%-8.0% HbA1c range was not associated with peripheral artery disease (HR 1.057, 95% CI 0.901-1.240; p=0.497).

For the composite endpoint PCO, HbA1c <6.5% combined with low-to-moderate variability was associated with a lower hazard (HR 0.850, 95% CI 0.792-0.912; p<0.001), whereas HbA1c >8.0% was consistently associated with a higher hazard irrespective of variability status (HR 1.298 and 1.284 for low-to-moderate and high variability, respectively; both p<0.001). High variability within the intermediate HbA1c range was also associated with a higher hazard of PCO (HR 1.095, 95% CI 1.006-1.191; p=0.035).

For ECO, both poor glycaemic control and high HbA1c variability were strongly associated with adverse outcomes. While HbA1c <6.5% combined with low-to-moderate variability was not associated with ECO (HR 0.999, 95% CI 0.969-1.029; p=0.926), high variability was associated with adverse outcomes across all HbA1c strata. The strongest associations were observed in participants with HbA1c >8.0% and high variability (HR 1.560, 95% CI 1.491-1.632; p<0.001), followed by those with HbA1c <6.5% and high variability (HR 1.448, 95% CI 1.357-1.546; p<0.001).

Overall, these findings suggest that associations between HbA1c variability and adverse outcomes were stronger for all-cause mortality and ECO than for individual non-fatal vascular outcomes. While high variability was consistently associated with mortality and ECO across HbA1c strata, myocardial infarction and peripheral artery disease were predominantly associated with higher mean HbA1c levels.

## Cardiovascular mortality

In the competing-risk analysis for cardiovascular mortality, including 6,568 cardiovascular deaths and 18,374 non-cardiovascular deaths as competing events, a progressive increase in adjusted SHRs was observed across categories of worsening glycaemic control and greater glycaemic variability. Compared with the reference group (low-to-moderate variability and HbA1c 6.5-8.0%), adjusted SHRs were 1.003 (95% CI 0.943-1.066; *p* = 0.926) for low-to-moderate variability with HbA1c <6.5% and 1.149 (95% CI 1.018-1.297; *p* = 0.024) for low-to-moderate variability with HbA1c >8.0% and 1.223 (95% CI 1.140-1.313; *p* <0.001) for high variability with HbA1c 6.5-8.0% and 1.369 (95% CI 1.203-1.557; *p* <0.001) for high variability with HbA1c <6.5% and 1.392 (95% CI 1.272-1.523; *p* <0.001) for high variability with HbA1c >8.0% (Figure 5).

**Figure 5.**
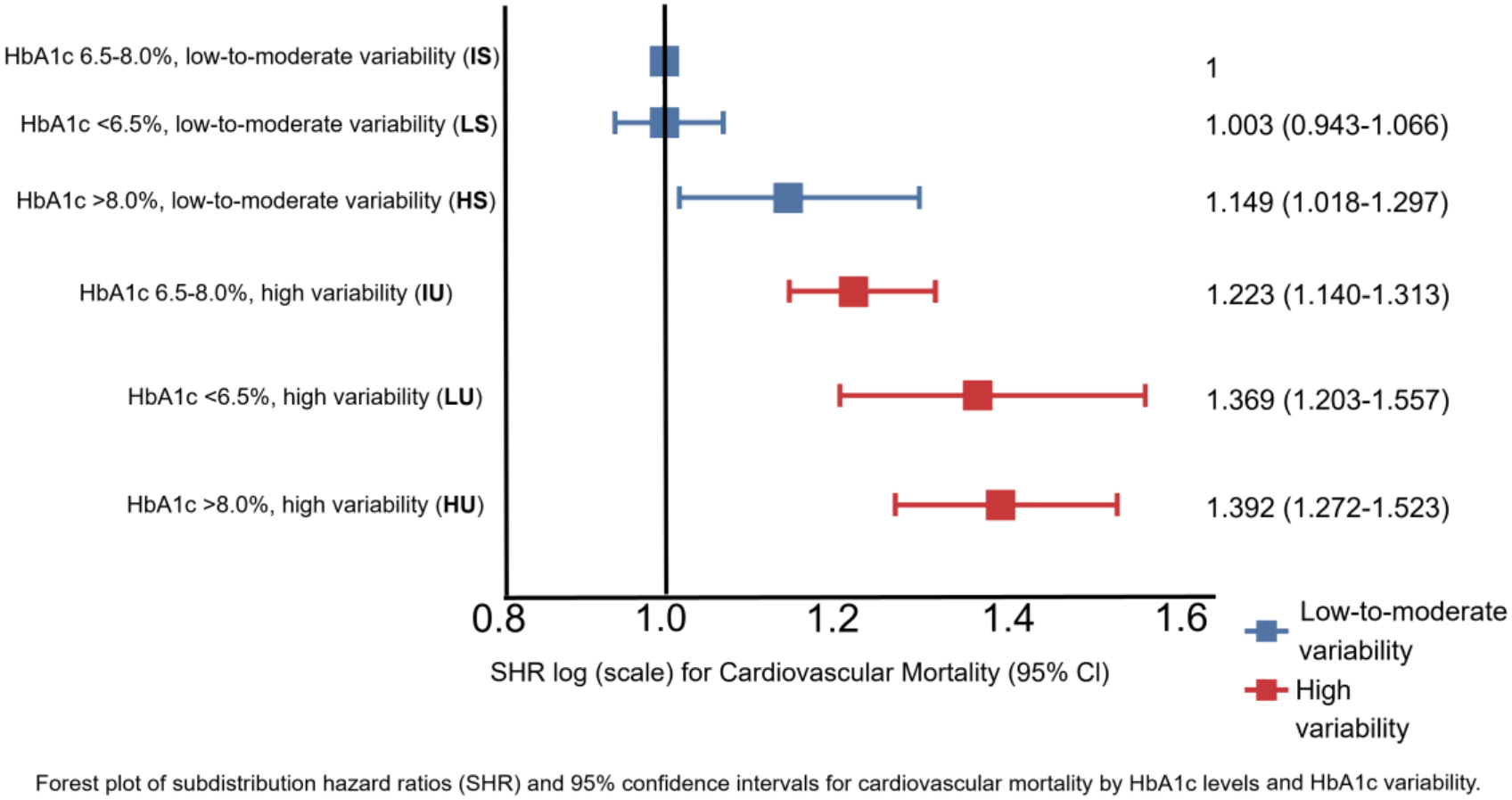
**Forest plot of subdistribution hazard ratios (SHRs) for cardiovascular mortality (95% CI) according to phenotypes**

The 5-year cumulative incidence of cardiovascular death increased progressively across HbA1c phenotypes defined by mean HbA1c level and glycaemic variability, ranging from 7.6% in the reference group to 12.4% among participants with HbA1c <6.5% and high variability (Gray’s test, p < 0.001) (Figure 6). The overall crude incidence rate of cardiovascular mortality was 21.14 per 1,000 person-years (95% CI 20.63-21.66).

**Figure 6.**
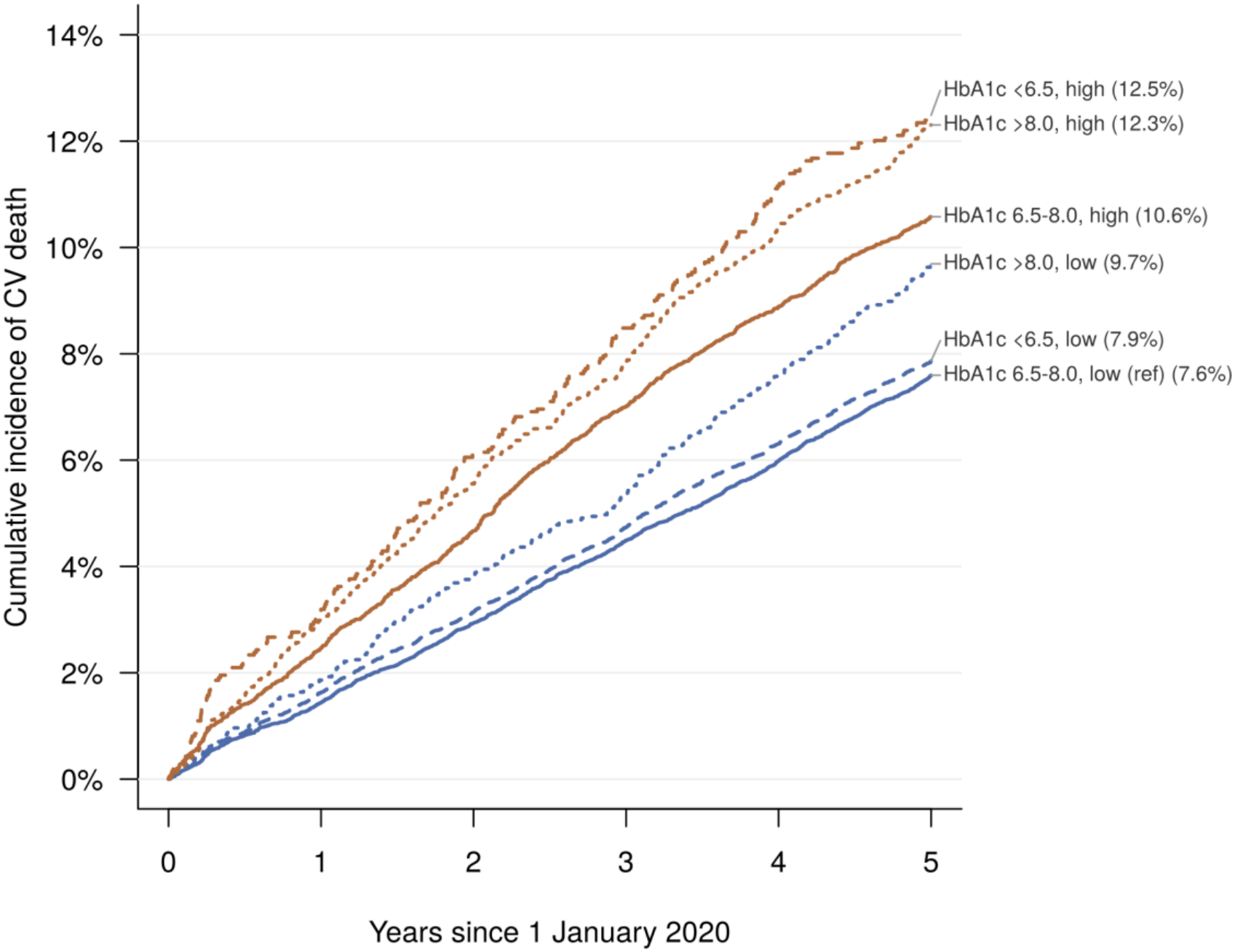
Five-Year Cumulative Incidence of Cardiovascular Death According to HbA1c Category and Glycaemic Variability

Overall, both the Fine-Gray subdistribution hazard ratios and the 5-year cumulative incidence estimates demonstrated a consistent stepwise increase in cardiovascular mortality across the HbA1c phenotypes, with the highest risks observed in groups with high HbA1c variability (Table 6). This pattern suggests that elevated HbA1c variability, irrespective of mean HbA1c levels, is associated with a substantially greater burden of cardiovascular mortality.

**Table 6.** Cardiovascular Mortality Across Combined HbA1c Phenotypes: Competing-Risk and Cause-Specific Analyses.

| **Phenotype** | **CV deaths** (n, % total deaths) | **Non-CV deaths** (n) | **Rate per 1,000 p-y** (95% CI) | **5-year CIF** (%) | **SHR Fine-Gray** (95% CI) | **p-value** | **Cause-specific HR** (95% CI) |
|---|---|---|---|---|---|---|---|
| HbA1c 6.5-8.0%, low-to-moderate variability (**IS**) (ref) | 2,116 (26.7) | 5,809 | 17.80 (17.05-18.58) | 7.57 | 1 (ref.) |  | 1 (ref.) |
| HbA1c <6.5%, low-to-moderate variability (**LS**) | 2,024 (26.0) | 5,773 | 18.77 (17.96-19.61) | 7.83 | 1.003 (0.943-1.066) | 0.926 | 1.012 (0.952-1.076) |
| HbA1c >8.0%, low -to-moderate variability (**HS**) | 302 (26.6) | 834 | 24.24 (21.58-27.13) | 9.63 | 1.149 (1.018-1.297) | 0.024 | 1.255 (1.112-1.416) |
| HbA1c 6.5-8.0%, high variability (**IU**) | 1,246 (25.9) | 3,565 | 27.48 (25.98-29.05) | 10.54 | 1.223 (1.140-1.313) | <0.001 | 1.327 (1.237-1.424) |
| HbA1c >8.0%, high variability (**HU**) | 618 (27.0) | 1,669 | 33.15 (30.59-35.87) | 12.28 | 1.392 (1.272-1.523) | <0.001 | 1.576 (1.440-1.724) |
| HbA1c <6.5%, high variability (**LU**) | 262 (26.6) | 724 | 34.67 (30.60-39.13) | 12.44 | 1.369 (1.203-1.557) | <0.001 | 1.527 (1.342-1.737) |

CV, cardiovascular; p-y, person-years; CI, confidence interval; CIF, cumulative incidence function; SHR, subdistribution hazard ratio; HR, hazard ratio. Phenotypes: L/I/H = mean HbA1c <6.5%, 6.5–8.0%, >8.0%, respectively; S = stable (low-to-moderate variability, HbA1c CV Q1–Q3); U = unstable (high variability, HbA1c CV Q4). Rates are crude, with exact Poisson 95% CIs. SHRs were estimated with Fine-Gray models, with non-cardiovascular death as a competing event; cause-specific HRs were estimated with Cox models in which non-cardiovascular deaths were censored. Both models were adjusted for age, sex, socioeconomic deprivation, smoking status, prior cardiovascular disease, dementia, heart failure, atrial fibrillation, chronic kidney disease, cancer, hypertension, dyslipidaemia, and use of aspirin, statins, RAAS inhibitors and SGLT2 inhibitors.

## Sensitivity analysis

In a landmark sensitivity analysis excluding participants who died during the first year of follow-up and redefining baseline as 1 January 2021, the associations between HbA1c phenotypes and study outcomes were essentially unchanged, supporting the robustness of the primary findings. Consistent with this, HR estimates from the main and landmark analyses differed only marginally (Supplementary Table S3; Figure 7).

**Figure 7.**
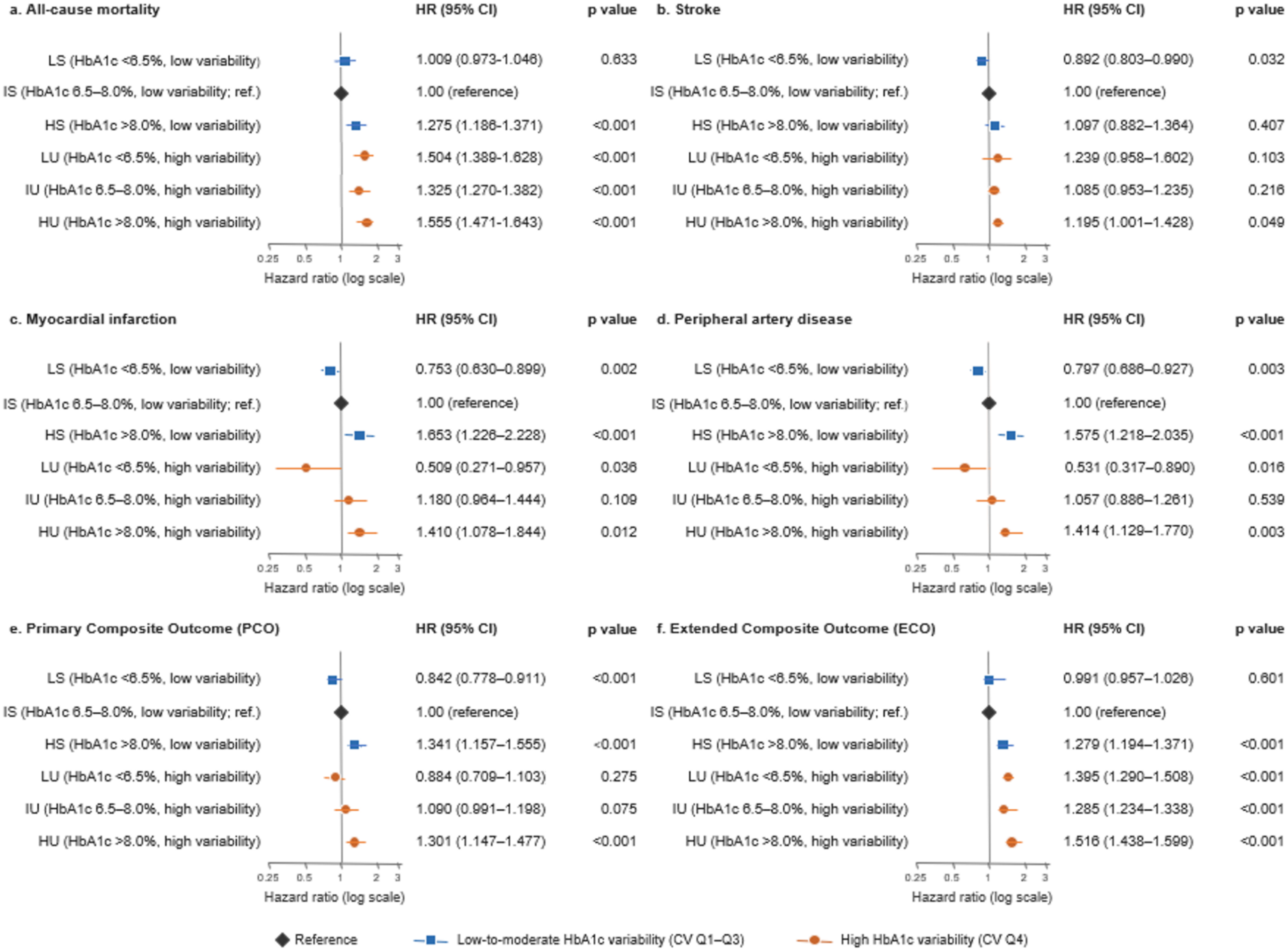
**Forest plot across categories of mean HbA1c and HbA1c variability in the landmark sensitivity analysis (4-year follow-up).** PCO: myocardial infarction, stroke or peripheral artery disease. ECO: PCO or all-cause death. Phenotypes: L/I/H = mean HbA1c <6.5%, 6.5–8.0%, >8.0%, respectively; S = stable (low-to-moderate variability, HbA1c CV Q1–Q3); U = unstable (high variability, HbA1c CV Q4). Mean HbA1c was calculated from all available HbA1c measurements obtained between 2015 and 2019 in individuals with at least five HbA1c determinations. Hazard ratios were adjusted for age, sex, socioeconomic deprivation, smoking status, prior cardiovascular disease, dementia, heart failure, atrial fibrillation, chronic kidney disease, cancer, hypertension, dyslipidaemia, and use of aspirin, statins, RAAS inhibitors and SGLT2 inhibitors.

## DISCUSSION

### Principal findings

In this large population-based cohort of adults aged 75 years and older with type 2 diabetes, we identified distinct prognostic patterns according to the combined assessment of long-term glycaemic exposure and glycaemic stability. Elevated HbA1c levels were more strongly associated with non-fatal cardiovascular events, whereas increased HbA1c variability was more consistently associated with all-cause and cardiovascular mortality. For mortality, the highest-risk profiles were generally observed among individuals exhibiting high HbA1c variability, regardless of their mean HbA1c category, suggesting that glycaemic instability conveys clinically relevant prognostic information beyond average glycaemic control. These findings support the notion that glycaemic exposure and glycaemic stability represent complementary dimensions of metabolic control and may contribute differently to the development of adverse outcomes in older adults with type 2 diabetes.

### HbA1c variability as an established predictor of adverse outcomes

Over the last decade, a growing body of evidence has established visit-to-visit HbA1c variability as an independent predictor of adverse outcomes in patients with type 2 diabetes. Several systematic reviews and meta-analyses have consistently demonstrated associations between higher HbA1c variability and increased risks of all-cause mortality, cardiovascular mortality, and major cardiovascular events (8, 9, 15, 16). Despite substantial heterogeneity in study populations, follow-up duration, and variability metrics, the overall conclusions have remained remarkably consistent.

These observations have been replicated in numerous large observational cohorts. In one of the largest studies published to date, Wan et al. (17) showed that increasing HbA1c variability was associated with higher risks of cardiovascular disease, cardiovascular mortality, and all-cause mortality, independent of usual HbA1c levels. Similar findings have subsequently been reported by Yang et al. (2015) (18), Wan et al. (2016) (19), Orsi et al. (2018) (5), Cardoso et al. (2018) (20), Forbes et al. (2018) (4),

Tseng et al. (2020) (21), Ceriello et al. (2022) (22), Tan et al. (2023) (23), Manosroi et al. (2023) (24), and Bowen et al. (2025) (25). Collectively, these studies support the reproducibility and robustness of the association between long-term glycaemic instability and adverse clinical outcomes.

Evidence derived from post hoc analyses of randomized clinical trials further strengthens this association. Analyses from the Look AHEAD study (26) and ACCORD trial demonstrated that visit-to-visit glycaemic variability was independently associated with all-cause mortality (6, 7, 10) and cardiovascular outcomes (7, 10), even after adjustment for mean or baseline HbA1c levels. Collectively, these findings indicate that the adverse prognostic impact of glycaemic instability is not confined to observational cohorts.

## Methodological approaches in previous studies

Although the association between HbA1c variability and adverse outcomes is now well established, the methodological approaches used to investigate this relationship have differed considerably. Most studies have quantified variability using standard deviation (SD) or coefficient of variation (CV), whereas others have used measures such as variation independent of the mean (VIM), average real variability (ARV), or HbA1c variability score (HVS). The CV is particularly attractive because it expresses variability relative to the mean HbA1c level, facilitating comparisons between individuals with different levels of glycaemic control and partially accounting for differences in average glycaemic exposure. Moreover, comparative analyses have suggested that HbA1c-CV may provide greater prognostic discrimination than other commonly used variability metrics for predicting microvascular complications (27). For these reasons, together with its straightforward clinical interpretation and widespread use in epidemiological studies, HbA1c-CV was selected as the primary measure of visit-to-visit HbA1c variability in the present study.

Importantly, many influential studies have sought to determine whether variability has prognostic value independent of average glycaemic exposure. To this end, indices of HbA1c variability have generally been adjusted for mean HbA1c levels in multivariable models or examined within strata defined according to baseline HbA1c categories or predefined HbA1c cut-off values. Most studies have adopted the former approach, including those by (20, 24, 28), whereas others explored the association within predefined HbA1c strata (4, 7, 9, 17, 22, 25). Consequently, the dominant question addressed by the literature has been whether glycaemic variability predicts adverse outcomes beyond mean glycaemic control.

However, this analytical framework may not fully reflect clinical reality. In routine practice, patients are simultaneously characterized by a given level of long-term glycaemic exposure and a specific degree of glycaemic stability. Evaluating these dimensions separately may therefore overlook potentially important interactions between them.

In addition, previous studies have reported evidence of an interaction between HbA1c variability and average glycaemic control. (17) observed that the association between HbA1c variability and adverse outcomes was particularly pronounced among patients with lower mean HbA1c levels. Similar observations were subsequently reported by Ceriello et al. (2022) (22) and Bowen et al. (2025) (25). Our results are consistent with the notion that HbA1c level and HbA1c variability should be considered jointly rather than as isolated determinants of risk.

## Differential associations with mortality and cardiovascular outcomes

One of the most relevant aspects of the present study is the simultaneous evaluation of HbA1c level and HbA1c variability through clinically interpretable glycaemic phenotypes. Although relatively uncommon, this approach has been explored previously. Tseng et al. (2020) (21) demonstrated that mean HbA1c and HbA1c variability provide complementary prognostic information for mortality, with the highest risk observed among individuals with both poor glycaemic control and high glycaemic variability. Their findings suggested that average glycaemic exposure and long-term glycaemic instability represent related but distinct dimensions of glycaemic burden.

Our findings are broadly consistent with this framework while extending it to a large real-world cohort composed exclusively of adults aged 75 years and older and to outcomes beyond mortality. By evaluating both mortality and cardiovascular events, we found that the prognostic implications of combined glycaemic phenotypes differed according to the clinical endpoint considered.

A particularly noteworthy finding of our study is the apparent divergence between predictors of mortality and predictors of cardiovascular events. Whereas elevated mean HbA1c levels were more strongly associated with non-fatal cardiovascular outcomes, greater HbA1c variability showed a stronger association with all-cause and cardiovascular mortality.

This distinction may have biological plausibility. Mean HbA1c primarily reflects cumulative glycaemic exposure and therefore may better capture processes involved in atherosclerotic burden, vascular damage, and progression of macrovascular disease. In contrast, HbA1c variability may reflect broader mechanisms that are not entirely captured by average glycaemic levels, including recurrent hypoglycaemia, oxidative stress, endothelial dysfunction, autonomic imbalance, treatment complexity, multimorbidity, frailty or reduced physiological reserve.

In very old adults, these factors may contribute more directly to mortality than to the occurrence of specific cardiovascular events. From this perspective, glycaemic variability may act not only as a marker of metabolic instability but also as an integrated indicator of biological vulnerability.

The excess mortality observed among participants with low mean HbA1c and high HbA1c variability warrants specific consideration. In this phenotype, the hazards of myocardial infarction and peripheral artery disease were lower than those observed in the reference group, whereas the crude mortality rate was the highest across all glycaemic phenotypes. One possible explanation for this apparent paradox is the competing risk of death, whereby a substantial proportion of participants died before they could experience a non-fatal vascular event. This hypothesis is plausible given the advanced age of the cohort and the markedly elevated mortality observed in this subgroup. An alternative, although not mutually exclusive, explanation is that this phenotype identifies individuals with severe underlying illness, frailty or reduced physiological reserve, factors that may contribute to both glycaemic instability and an increased risk of death. However, the associations remained essentially unchanged in the landmark analysis excluding deaths occurring during 2020, making it less likely that reverse causation or early mortality alone accounts for the observed findings.

More broadly, these observations may help explain why HbA1c variability showed a stronger association with mortality outcomes than with incident cardiovascular events in our study, whereas mean HbA1c remained more strongly associated with non-fatal cardiovascular outcomes. In very old adults, glycaemic variability may reflect not only metabolic instability but also broader biological vulnerability that is not fully captured by average HbA1c levels. Nevertheless, these hypotheses remain speculative. The observational design of our study does not permit identification of the causal pathways linking glycaemic instability to mortality, and further studies are required to determine whether these associations reflect direct biological effects or broader markers of clinical complexity and frailty.

## Clinical implications

Taken together, these findings suggest that HbA1c variability conveys prognostic information beyond that provided by average glycaemic exposure alone. The consistency of this association across studies employing different methodological approaches, including adjustment for mean HbA1c and analyses stratified by baseline glycaemic control, reinforces the potential clinical relevance of glycaemic instability as an independent risk marker.

Current diabetes management guidelines advocate individualized glycaemic targets in older adults according to life expectancy, comorbidity burden, functional status, and patient-centred treatment goals (11). Within this framework, our findings suggest that assessment of mean HbA1c alone may not be sufficient to fully characterize prognosis in this population. Older individuals with similar average HbA1c levels may experience substantially different patterns of long-term glycaemic control, which could translate into different levels of mortality risk, consistent with previous evidence showing that mean HbA1c and HbA1c variability provide complementary prognostic information and that mortality risk varies according to their combined profile (21).

The incorporation of HbA1c variability into routine clinical assessment may therefore provide additional prognostic information and facilitate the identification of older adults at increased risk despite apparently satisfactory average glycaemic control. In particular, repeated fluctuations in HbA1c could help identify individuals who may benefit from closer monitoring, a more comprehensive review of treatment adherence, medication changes, intercurrent illness, or other factors contributing to glycaemic instability. Although these potential applications remain to be formally evaluated, they are aligned with the broader principle of individualized diabetes management in older adults advocated by current clinical guidelines (11).

More broadly, the present findings support a multidimensional interpretation of glycaemic control in which both the level of long-term glycaemic exposure and its stability over time are taken into account when assessing prognosis. From this perspective, HbA1c variability may complement conventional measures of glycaemic exposure and contribute to a more nuanced assessment of risk in older adults with diabetes, extending previous observations on the joint prognostic value of mean HbA1c and glycaemic variability (21).

Nevertheless, whether reducing HbA1c variability directly translates into improved clinical outcomes remains uncertain. The available evidence is predominantly observational and therefore does not establish a causal relationship. Consequently, HbA1c variability should currently be regarded primarily as a prognostic marker rather than as an established therapeutic target. Further prospective studies and intervention trials are needed to determine whether strategies specifically aimed at improving long-term glycaemic stability can reduce mortality and other adverse health outcomes in older populations.

## Strengths and limitations

The present study has several strengths. It was based on a large population-based cohort representative of routine clinical practice and included a substantial number of adults aged 75 years and older, a population that remains underrepresented in studies of glycaemic variability. Repeated HbA1c measurements over a five-year exposure period enabled a robust assessment of long-term glycaemic variability. Furthermore, glycaemic phenotypes were defined entirely during a pre-baseline exposure window (2015–2019), ensuring a clear temporal separation between exposure assessment and outcome follow-up and strengthening the interpretation of their prognostic significance. Linkage with the national mortality registry allowed complete ascertainment of mortality, with no loss to follow-up for this outcome. Finally, the joint evaluation of mean HbA1c and HbA1c variability through clinically interpretable glycaemic phenotypes provides a clinically meaningful framework that extends previous studies focused primarily on the independent effects of these measures.

Several limitations should also be acknowledged. First, the retrospective observational design precludes causal inference. Second, residual confounding remains possible despite adjustment for multiple covariates. Information regarding factors potentially influencing glycaemic variability, including treatment modifications, medication adherence, hypoglycaemic episodes, nutritional status, frailty indicators, and comprehensive geriatric assessment measures, was limited. In addition, functional status (Barthel Index), body mass index, renal function, and blood pressure could not be included in the final models because of the high proportion of missing data.

Third, reverse causation cannot be excluded. In older adults, the combination of low mean HbA1c and high HbA1c variability may reflect frailty, malnutrition, functional decline, advanced comorbidity, or end-of-life trajectories rather than a direct biological effect of glycaemic control. Although the associations remained essentially unchanged in landmark analyses excluding deaths occurring during 2020, this possibility cannot be completely ruled out.

Fourth, HbA1c variability was derived from measurements obtained in routine clinical practice and therefore reflects long-term visit-to-visit fluctuations rather than short-term glycaemic variability measurable by continuous glucose monitoring. Moreover, glycaemic phenotypes were defined only once during the exposure period, and subsequent changes in mean HbA1c or glycaemic variability during follow-up were not captured. In addition, HbA1c was measured at irregular intervals, so variability may partly reflect differences in monitoring intensity, and the requirement of at least five measurements may have selected patients with closer follow-up. The threshold used to define high variability (upper quartile of the coefficient of variation) was derived from our own data, which limits comparison with studies that used other variability indices or cut-off points.

Finally, cardiovascular mortality was based on the underlying cause recorded on death certificates and may be subject to some degree of misclassification in very old individuals with multiple comorbid conditions. Non-fatal vascular events were obtained from primary care records, and some events may not have been recorded. In addition, follow-up began with the first wave of the COVID-19 pandemic, which caused a marked excess of mortality among older adults in Madrid in 2020, although the results were essentially unchanged in the landmark analysis that excluded deaths during that year. Because the study population consisted exclusively of adults aged 75 years and older, extrapolation of these findings to younger populations should also be undertaken with caution.

## Conclusions

In this large population-based cohort of adults aged 75 years and older with type 2 diabetes, mean HbA1c levels and HbA1c variability demonstrated distinct associations with adverse outcomes. Whereas higher mean HbA1c levels were more strongly associated with non-fatal cardiovascular events, increased HbA1c variability was more consistently associated with all-cause and cardiovascular mortality.

These findings support the concept that glycaemic exposure and glycaemic stability represent complementary but non-equivalent dimensions of metabolic control. Assessment of both dimensions through combined glycaemic phenotypes may provide a more informative approach to risk stratification than consideration of either measure alone. Future studies should determine whether interventions specifically aimed at improving glycaemic stability, beyond reducing mean HbA1c, translate into better clinical outcomes among older adults with type 2 diabetes.

## List of abbreviations

Aged-Madrid Study: Aging in Madrid Study
BMI: Body Mass Index
CI: Confidence Interval
CV: Coefficient of Variation
DBP: Diastolic Blood Pressure
DPP-4: Dipeptidyl Peptidase-4
ECO: Extended Composite Outcome
eGFR: Estimated Glomerular Filtration Rate
EMR: Electronic Medical Record
FPG: Fasting Plasma Glucose
HbA1c: Glycated Haemoglobin
HDL: High-Density Lipoprotein Cholesterol
HR: Hazard Ratio
HS: High Stable phenotype
HU: High Unstable phenotype
INE: Spanish National Statistics Institute (Instituto Nacional de Estadística)
IS: Intermediate Stable phenotype
IU: Intermediate Unstable phenotype
LDL: Low-Density Lipoprotein Cholesterol
LS: Low Stable phenotype
LU: Low Unstable phenotype
MEDEA: Mortality in Small Spanish Areas and Socioeconomic and Environmental Inequalities Index
PCO: Primary Composite Outcome
RAAS: Renin-Angiotensin-Aldosterone System
SBP: Systolic Blood Pressure
SGLT2: Sodium-Glucose Cotransporter-2
SHR: Subdistribution Hazard Ratio
SD: Standard Deviation
STROBE: Strengthening the Reporting of Observational Studies in Epidemiology
T2DM: Type 2 Diabetes Mellitus

## Declarations

### Ethics approval and consent to participate

The study was approved by the Regional Research Ethics Committee of Medicines of Madrid (CEIMR) (protocol code CV_AGED-COVID-01-20 and date of approval 5 October 2020) and the Central Primary Care Research Commission, in accordance with the Declaration of Helsinki and GDPR. The Ethics Committee did not require informed consent because the research was performed with secondary data.

## Consent for publication

Not applicable.

## Availability of data and materials

The datasets generated and/or analysed during the current study are available from the corresponding author upon reasonable request.

## Author information

P. Lorenzana-Honorato, C. de Burgos-Lunar and M.A. Salinero-Fort contributed equally to this work.

## Authors’ contributions

Database design: J. Cárdenas-Valladolid, C. de Burgos-Lunar, MA. Salinero-Fort; data collection: J. Cárdenas-Valladolid; formal analysis and statistical methodology: C. de Burgos-Lunar, MA. Salinero-Fort; manuscript conceptualization: MA. Salinero-Fort, P. Lorenzana-Honorato; writing of the manuscript: P. Lorenzana-Honorato, MA. Salinero-Fort; manuscript and data collection supervision: C. de Burgos-Lunar, J. Mostaza, FJ. San Andrés-Rebollo, MV. Castell-Alcalá, A. Gutiérrez-Misis, I. Uriarte-Ayestarán. Funding acquisition: MA. Salinero-Fort, FJ. San Andrés-Rebollo. All authors reviewed the manuscript and agreed to the published version of the manuscript.

## Data Availability

We conducted a retrospective cohort study within the Aged-Madrid Study using routinely collected electronic medical records (EMRs) from primary care practices operating with the AP-Madrid system. This network comprises 424 primary care practices and 3,881 general practitioners, providing population-wide coverage in Madrid (Spain). Mortality data were obtained through linkage with the national mortality registry of the Spanish National Statistics Institute.

## Acknowledgements

The authors acknowledge the use of Microsoft Copilot (<u>Microsoft Copilot</u>) and Perplexity (Perplexity AI Inc.; available at <u>Perplexity</u>) as AI-assisted language editing tools to improve the clarity, readability, and fluency of the manuscript. These tools were used exclusively to support language editing and text refinement. They did not contribute to the study conception or design, data collection, data analysis, interpretation of results, or decision-making processes. All outputs generated by these tools were critically reviewed and edited by the authors, who take full responsibility for the final content of the manuscript.

The authors are grateful to all healthcare professionals involved in the care of patients included in this study. Their systematic recording of clinical information in electronic health records provided the real-world data that made this research possible.

## Supplementary Information

Supplementary Material: Table S1. STROBE Statement Checklist for Cohort Studies; Table S2. Generalized variance inflation factors (GVIFs) for all variables in the multivariable Cox regression model; Table S3. Comparison of hazard ratios between the primary and sensitivity analyses; Tables S4–S6. Crude incidence rates of myocardial infarction, stroke and peripheral artery disease according to mean HbA1c level and HbA1c variability; Figure S1. Smoothed scaled Schoenfeld residuals for each HbA1c phenotype in the multivariable Cox model for all-cause mortality.

