## Supplementary Material. for "Association of Mean HbA1c and HbA1c Variability With Mortality and Vascular Outcomes in Adults ≥75 Years With Type 2 Diabetes"

**Supplementary Table S1.** STROBE Statement-Checklist for Cohort Studies. The checklist details compliance with the Strengthening the Reporting of Observational Studies in Epidemiology (STROBE) recommendations and indicates the manuscript sections where each reporting item is addressed.

| | | | |
|---|---|---|---|
| Title | Indicate the study design in the title or abstract | Title | 1 |
| Abstract | Provide an informative and balanced summary of objectives, methods, results, and conclusions | Abstract | 3 |
| Background/Rationale | Explain the scientific background and rationale for the investigation | Background | 5 |
| Objectives | State specific objectives and any prespecified hypotheses | Objective | 5 |
| Study Design | Present key elements of the study design early in the manuscript | Materials and Methods; Study Design and Data Sources | 6 |
| Setting | Describe the setting, locations, and relevant dates, including periods of recruitment, exposure, follow-up, and data collection | Study Design and Data Sources; Follow-up and Outcomes | 6, 8 |
| Participants | Describe eligibility criteria and methods of participant selection | Study Population | 6 |
| Variables | Clearly define outcomes, | Assessment of Mean HbA1c and HbA1c | 6, 8-9 |

| | | | |
|---|---|---|---|
| | exposures, potential confounders, and effect modifiers | Variability; Follow-up and Outcomes; Covariates | |
| Data Sources/Measurement | Provide sources of data and details of assessment methods | Study Design and Data Sources; Covariates | 6, 9 |
| Bias | Describe any efforts undertaken to address potential sources of bias | Statistical Analysis; Sensitivity Analysis | 9-10, 25, 26 |
| Study Size | Explain how the study size was determined | Study Population; Figure 1 | 6-7 |
| Quantitative Variables | Explain how quantitative variables were handled in the analyses | Assessment of Mean HbA1c and HbA1c Variability; Statistical Analysis | 6, 9-10 |
| Statistical Methods | Describe all statistical methods, including methods used to control for confounding | Statistical Analysis | 9-10 |
| Participants (Results) | Report numbers of individuals at each stage of the study | Figure 1; Results | 7, 11-12 |
| Descriptive Data | Report characteristics of study participants and relevant clinical information | Table 1; Table 2 | 11-15 |
| Outcome Data | Report numbers of outcome events or summary measures over time | Tables 3-6; Supplementary Tables S4–S6 | 17-19 |
| Main Results | Provide unadjusted and adjusted | Figures 4-5 and 7; Table 6; | 20-24 |

| | | | |
|---|---|---|---|
| | estimates, including 95% confidence intervals | Supplementary Table S3 | |
| Other Analyses | Report subgroup analyses, sensitivity analyses, and additional analyses performed | Sensitivity analysis; Figure 7; Supplementary Table S3 | 25-26 |
| Key Results | Summarise key findings with reference to study objectives | Discussion: Principal findings | 27-30 |
| Limitations | Discuss study limitations, including potential sources of bias or imprecision | Discussion: Strengths and limitations | 30-31 |
| Interpretation | Provide an overall interpretation of the results considering objectives and limitations | Discussion | 30-31 |
| Generalisability | Discuss the external validity and generalisability of the findings | Discussion: Strengths and limitations | 30 |
| Funding | Describe the source of funding and the role of funders | Funding | 33 |
| Ethics Approval | Report ethics committee approval and consent procedures where applicable | Declarations: Ethics approval and consent to participate | 33 |

**Supplementary Table S2**. Generalized variance inflation factors (GVIFs) for all variables included in the multivariable Cox regression model, showing no evidence of relevant multicollinearity.

| Variable | Df | GVIF | GVIF^(1/(2·Df)) |
| --- | --- | --- | --- |
| HbA1c phenotype (6 categories) | 5 | 1.06 | 1.01 |
| Age | 1 | 1.17 | 1.08 |
| Sex | 1 | 1.14 | 1.07 |
| MEDEA deprivation index | 1 | 1.01 | 1.01 |
| Smoking | 1 | 1.05 | 1.02 |
| Prior cardiovascular disease | 1 | 1.17 | 1.08 |
| Dementia | 1 | 1.04 | 1.02 |
| Heart failure | 1 | 1.11 | 1.05 |
| Atrial fibrillation | 1 | 1.19 | 1.09 |
| Chronic kidney disease | 1 | 1.03 | 1.01 |
| Cancer | 1 | 1.02 | 1.01 |
| Hypertension | 1 | 1.26 | 1.12 |
| Dyslipidaemia | 1 | 1.16 | 1.08 |
| Aspirin | 1 | 1.23 | 1.11 |
| Statins | 1 | 1.27 | 1.13 |
| RAAS inhibitors | 1 | 1.26 | 1.12 |
| SGLT2 inhibitors | 1 | 1.07 | 1.03 |

Generalized variance inflation factors (GVIFs) were calculated for all variables in the multivariable Cox model, including age and the HbA1c phenotype (five indicator terms versus IS). For variables with one degree of freedom, the GVIF equals the conventional VIF; GVIF^(1/(2·Df)) allows comparison across variables with different degrees of freedom. All values were <1.3, indicating no relevant multicollinearity.

**Supplementary Table S3**. Comparison of hazard ratios between the primary and sensitivity analyses for the HU phenotype (mean HbA1c >8.0% with high variability) versus the reference phenotype (IS)

| Outcome | HR (Primary analysis) | 95% CI | HR (Sensitivity analysis) | 95% CI | Relative change (%) |
| --- | --- | --- | --- | --- | --- |
| Myocardial infarction | 1.417 | 1.119-1.793 | 1.410 | 1.078-1.844 | -0.5 |
| Stroke | 1.179 | 1.008-1.378 | 1.195 | 1.001-1.428 | +1.4 |
| Peripheral artery disease | 1.376 | 1.122-1.686 | 1.414 | 1.129-1.770 | +2.8 |
| All-cause mortality | 1.604 | 1.530-1.680 | 1.555 | 1.471-1.643 | -3.1 |
| Cardiovascular mortality (SHR, Fine-Gray) | 1.392 | 1.272-1.523 | 1.413 | 1.275-1.566 | +1.5 |
| Primary composite outcome | 1.284 | 1.149-1.436 | 1.301 | 1.147-1.477 | +1.3 |
| Extended composite outcome | 1.560 | 1.491-1.632 | 1.516 | 1.438-1.599 | -2.8 |

**Relative change (%)** was calculated as the percentage difference between hazard ratios obtained in the primary and sensitivity analyses. Positive values indicate stronger associations in the sensitivity analysis, whereas negative values indicate attenuation of the association. In the sensitivity analysis, the index date was shifted to January 1, 2021, excluding deaths occurring during 2020 and effectively removing the first year of follow-up to minimize potential mortality-related bias. Relative changes were modest (−3.1% to +2.8%), with largely overlapping 95% confidence intervals and preservation of statistical significance across outcomes, supporting the robustness of the findings.

**Supplementary Table S4**. Crude incidence rates of myocardial infarction per 1000 person-years according to mean HbA1c level and HbA1c variability

| HbA1c category and variability group | N | Number of MI events | Person-years | MI rate per 1000 p-y | 95% CI |
| --- | --- | --- | --- | --- | --- |
| Overall | 75,607 | 954 | 304,609 | 3.13 | 2.94-3.34 |
| **Low-to-moderate variability (Stable)** | | | | | |
| HbA1c <6.5 (LS) | 25,733 | 259 | 105,889 | 2.45 | 2.16-2.76 |
| HbA1c 6.5-8.0 (IS) | 27,857 | 368 | 116,434 | 3.16 | 2.85-3.50 |
| HbA1c >8.0 (HS) | 3116 | 59 | 12,185 | 4.84 | 3.69-6.25 |
| **High variability (Unstable)** | | | | | |
| HbA1c <6.5 (LU) | 2098 | 12 | 7439 | 1.61 | 0.83-2.82 |
| HbA1c 6.5-8.0 (IU) | 11,780 | 169 | 44,459 | 3.80 | 3.25-4.42 |
| HbA1c >8.0 (HU) | 5023 | 87 | 18,202 | 4.78 | 3.83-5.90 |

Follow-up from 1 January 2020 to the first myocardial infarction event, death, deregistration from the health system for reasons other than death, or 31 December 2024, whichever came first. Events were counted only when they occurred within follow-up. 95% CIs are exact Poisson intervals. MI, myocardial infarction; HbA1c, glycated haemoglobin; CI, confidence interval; p-y, person-years; LS, low HbA1c/stable variability; IS, intermediate HbA1c/stable variability; HS, high HbA1c/stable variability; LU, low HbA1c/unstable variability; IU, intermediate HbA1c/unstable variability; HU, high HbA1c/unstable variability.

**Supplementary Table S5**. Crude incidence rates of stroke per 1000 person-years according to mean HbA1c level and HbA1c variability

| HbA1c category and variability group | N | Number of strokes | Person-years | Stroke rate per 1000 p-y | 95% CI |
| --- | --- | --- | --- | --- | --- |
| Overall | 75,607 | 2606 | 301,654 | 8.64 | 8.31-8.98 |
| **Low-to-moderate variability (Stable)** | | | | | |
| HbA1c <6.5 (LS) | 25,733 | 788 | 104,994 | 7.51 | 6.99-8.05 |
| HbA1c 6.5-8.0 (IS) | 27,857 | 995 | 115,316 | 8.63 | 8.10-9.18 |
| HbA1c >8.0 (HS) | 3116 | 123 | 12,047 | 10.21 | 8.49-12.18 |
| **High variability (Unstable)** | | | | | |
| HbA1c <6.5 (LU) | 2098 | 78 | 7323 | 10.65 | 8.42-13.29 |
| HbA1c 6.5-8.0 (IU) | 11,780 | 432 | 43,968 | 9.83 | 8.92-10.80 |
| HbA1c >8.0 (HU) | 5023 | 190 | 18,006 | 10.55 | 9.10-12.16 |

Follow-up from 1 January 2020 to the first stroke event, death, deregistration from the health system for reasons other than death, or 31 December 2024, whichever came first. Events were counted only when they occurred within follow-up. 95% CIs are exact Poisson intervals. HbA1c, glycated haemoglobin; CI, confidence interval; p-y, person-years; LS, low HbA1c/stable variability; IS, intermediate HbA1c/stable variability; HS, high HbA1c/stable variability; LU, low HbA1c/unstable variability; IU, intermediate HbA1c/unstable variability; HU, high HbA1c/unstable variability.

**Supplementary Table S6**. Crude incidence rates of peripheral artery disease per 1000 person-years according to mean HbA1c level and HbA1c variability

| HbA1c category and variability group | N | Number of PAD events | Person-years | PAD rate per 1000 p-y | 95% CI |
|---|---|---|---|---|---|
| Overall | 75,607 | 1300 | 303,853 | 4.28 | 4.05-4.52 |
| **Low-to-moderate variability (Stable)** | | | | | |
| HbA1c <6.5 (LS) | 25,733 | 359 | 105,670 | 3.40 | 3.05-3.77 |
| HbA1c 6.5-8.0 (IS) | 27,857 | 502 | 116,175 | 4.32 | 3.95-4.72 |
| HbA1c >8.0 (HS) | 3116 | 83 | 12,131 | 6.84 | 5.45-8.48 |
| **High variability (Unstable)** | | | | | |
| HbA1c <6.5 (LU) | 2098 | 22 | 7415 | 2.97 | 1.86-4.49 |
| HbA1c 6.5-8.0 (IU) | 11,780 | 218 | 44,311 | 4.92 | 4.29-5.62 |
| HbA1c >8.0 (HU) | 5023 | 116 | 18,152 | 6.39 | 5.28-7.66 |

Follow-up from 1 January 2020 to the first peripheral artery disease event, death, deregistration from the health system for reasons other than death, or 31 December 2024, whichever came first. Events were counted only when they occurred within follow-up. 95% CIs are exact Poisson intervals. PAD, peripheral artery disease; HbA1c, glycated haemoglobin; CI, confidence interval; p-y, person-years; LS, low HbA1c/stable variability; IS, intermediate HbA1c/stable variability; HS, high HbA1c/stable variability; LU, low HbA1c/unstable variability; IU, intermediate HbA1c/unstable variability; HU, high HbA1c/unstable variability.

**Supplementary Figure S1**. Proportional hazards assumption for the HbA1c phenotypes in the multivariable Cox model for all-cause mortality: smoothed scaled Schoenfeld residuals (beta(t)) for each phenotype versus the reference (IS).

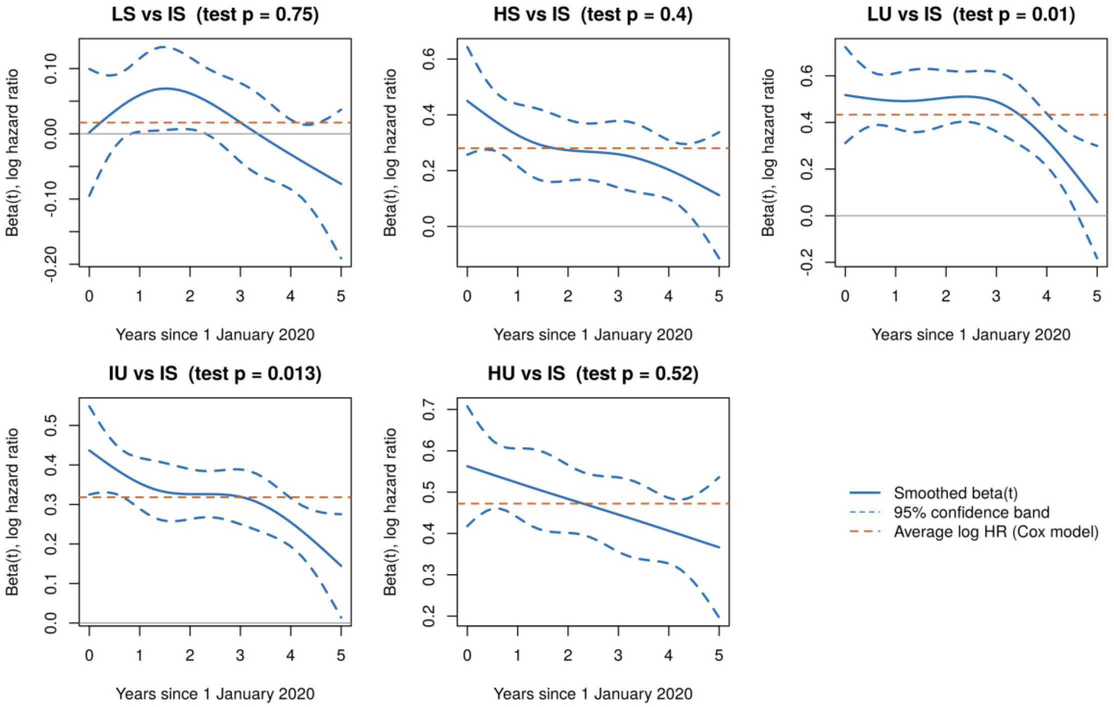



Solid lines show the smoothed time-varying log hazard ratio with its 95% confidence band; dashed orange lines show the average log hazard ratio estimated by the Cox model. P values are from the Grambsch–Therneau test (Kaplan–Meier time transformation). The test for the phenotype term was statistically significant ($\chi^2 = 24.9$, 5 df, $p < 0.001$); departures were confined to LU ($p = 0.010$) and IU ($p = 0.013$), whose hazard ratios were higher early in follow-up and attenuated over time, remaining above 1 throughout. Model adjusted for age, sex, MEDEA deprivation index, smoking, prior cardiovascular disease, dementia, heart failure, atrial fibrillation, chronic kidney disease, cancer, hypertension, dyslipidaemia, and use of aspirin, statins, RAAS inhibitors and SGLT2 inhibitors.
